# Pharmacologic modulation of hippocampal excitation-inhibition imbalance in schizophrenia

**DOI:** 10.64898/2026.12.03.26369457

**Authors:** Maxwell J Roeske, Suzanne Avery, Baxter Rogers, Simon N. Vandekar, Kristan Armstrong, Heather Burrell Ward, Neil D. Woodward, Stephan Heckers

**Affiliations:** Department of Psychiatry and Behavioral Sciences, Vanderbilt Health, Nashville, TN, USA; Vanderbilt University Institute of Imaging Science, Nashville, TN, USA; Department of Biostatistics, Vanderbilt Health, Nashville, TN, USA

## Abstract

**Background:** Hippocampal hyperactivity is a proposed treatment target for schizophrenia that results from an excitation-inhibition (E-I) imbalance, but whether this circuit dysfunction can be reliably detected and modulated remains unknown. We tested whether hippocampal E-I imbalance represents a measurable and pharmacologically modifiable neural abnormality in schizophrenia using the BOLD-derived Hurst exponent, a novel neuroimaging measure linked to E-I metrics.

**Methods:** Thirty individuals with schizophrenia and 30 healthy participants completed a randomized, double-blind, placebo-controlled crossover study receiving a single 500 mg dose of levetiracetam (LEV) or placebo, followed by resting-state functional MRI acquisition and measurement of serum LEV concentrations. Linear mixed-effects models tested whether 1) individuals with schizophrenia exhibited lower hippocampal Hurst exponent, 2) low-dose levetiracetam differentially increased hippocampal Hurst exponent in schizophrenia, and 3) placebo-condition Hurst and serum LEV concentrations were associated with LEV-related change in hippocampal Hurst exponent.

**Results:** Under placebo conditions, hippocampal Hurst exponent was lower in schizophrenia, consistent with hippocampal hyperactivity. LEV increased hippocampal Hurst exponent in schizophrenia, but not in healthy participants, attenuating the placebo-condition group difference. Within the schizophrenia group, lower placebo-condition Hurst exponent was associated with larger LEV-related increases. Higher serum concentrations were associated with larger LEV-related increases across groups.

**Conclusions:** These findings strengthen the rationale for hippocampal E-I imbalance as a mechanistically informed therapeutic target in schizophrenia and support the Hurst exponent as a candidate translational neuroimaging biomarker of circuit dysfunction and target engagement.

## INTRODUCTION

Excitation-inhibition (E-I) imbalance has emerged as a core circuit-level mechanism in the pathophysiology of schizophrenia (1, 2). Converging evidence links disruptions in E-I balance to positive and negative symptoms and cognitive deficits in schizophrenia (3–5). These findings position E-I imbalance as a promising therapeutic target for schizophrenia (6), with the hippocampus emerging as a particularly important site of circuit dysfunction and potential intervention (5, 7, 8).

Contemporary neural models propose that hippocampal E-I imbalance contributes to downstream network dysfunction and dopamine dysregulation in schizophrenia (9–11). Dysfunction of fast-spiking parvalbumin-positive (PV+) interneurons is hypothesized to drive hippocampal E-I imbalance by reducing inhibitory control of hippocampal pyramidal neurons, increasing pyramidal cell firing (12). Conventional neuroimaging techniques can detect this aggregate increase in activity, which is referred to as hippocampal hyperactivity (13). Hippocampal hyperactivity has been associated with symptom severity, transition to psychosis, and illness progression, making it both a candidate biomarker and promising therapeutic target for schizophrenia (14–16). However, conventional neuroimaging measures primarily quantify aggregate neural or hemodynamic activity rather than underlying circuit dynamics governing E-I balance (2, 15). Therefore, despite strong experimental support for hippocampal E-I imbalance as a therapeutic target, it remains difficult to determine whether candidate interventions successfully normalize the underlying neural dysfunction in humans. This gap is a major obstacle to the development and evaluation of mechanism-based treatments for schizophrenia.

The Hurst exponent is a measure of the long-range temporal organization of spontaneous BOLD activity that has emerged as a promising noninvasive neuroimaging index of E-I balance (17). At rest, the BOLD signal at a given brain location fluctuates around its mean, with both quick fluctuations and slower changes (18). When the BOLD signal remains above or below its mean for relatively long periods of time, the Hurst exponent value is higher (19). When the BOLD signal changes more rapidly with peaks and troughs, the Hurst exponent value is lower. These temporal properties are hypothesized to reflect the balance of excitatory and inhibitory synaptic activity. Inhibition constrains and coordinates neural firing, producing temporally coherent activity (20). A relative increase in excitation produces faster, less correlated fluctuations (20). Computational models and experimental studies support this hypothesis by demonstrating systematic changes in Hurst exponent following manipulation of E-I balance with spatial and temporal specificity (17, 20). Regional variation in the BOLD-derived Hurst exponent is associated with markers of PV+ interneurons in humans and PV+ cell density in mice, but not with markers of other interneuron populations, supporting its biological specificity for mechanisms implicated in schizophrenia (21). To date, three studies have investigated BOLD-derived Hurst in schizophrenia and reported reduced Hurst exponent, consistent with a shift in E-I balance toward excitation, in regions with strong prior evidence for E-I imbalance such as the hippocampus, anterior cingulate cortex (ACC), and dorsolateral prefrontal cortex (DLPFC) (22) and averaged across the whole brain (23, 24). Altogether, these findings position the Hurst exponent as a mechanistically relevant translational marker capable of measuring hippocampal E-I dysfunction in schizophrenia.

We previously conducted a randomized, placebo-controlled crossover trial investigating the impact of levetiracetam (LEV) on hippocampal resting-state activity in 30 healthy participants and 30 individuals with schizophrenia (25). LEV is an anti-epileptic medication that modulates synaptic neurotransmission through multiple mechanisms relevant to hippocampal E-I balance, including regulation of neurotransmitter release by binding synaptic vesicle glycoprotein 2A (SV2A), and modulation of parvalbumin interneuron activity via Kv3.1 channels (26). Consistent with these mechanisms, preclinical work demonstrates that LEV reverses hippocampal pyramidal neuron hyperactivity, normalizes downstream dopamine neuron population activity, and attenuates behavioral and cognitive deficits in neurodevelopmental (26) and pharmacologic rodent models of schizophrenia (27). These findings provide preclinical evidence that LEV can restore hippocampal E-I balance and normalize hippocampal circuit dysfunction in schizophrenia. In our previous trial, we observed hippocampal hyperactivity in schizophrenia under placebo conditions when measured with the fractional amplitude of low frequency fluctuations (fALFF), consistent with prior studies (25, 28). However, we did not detect a significant effect of LEV or group-by-treatment interaction. Whether a neuroimaging measure more closely linked to hippocampal E-I balance can detect the underlying circuit abnormality and its pharmacologic modulation in schizophrenia remains unknown.

Here, we reanalyzed data from this randomized pharmaco-MRI study using the Hurst exponent as an index of hippocampal E-I balance. We tested whether (1) individuals with schizophrenia exhibited lower hippocampal Hurst exponent, indicative of a shift toward greater E-I ratio and hippocampal hyperactivity, under placebo conditions, (2) low-dose LEV differentially increased hippocampal Hurst exponent in schizophrenia, and (3) placebo-condition hippocampal Hurst exponent and serum LEV concentrations were associated with the within-person difference in hippocampal Hurst exponent between LEV and placebo. Secondary analyses descriptively compared the placebo-condition Hurst exponent group effects across established hippocampal neuroimaging measures analyzed in the same participants and tested for group and treatment effects in two other brain regions with significant evidence for E-I imbalance, the ACC and DLPFC. By integrating an E-I-sensitive neuroimaging metric with a randomized pharmacologic perturbation design, this study allowed us to evaluate hippocampal circuit dysfunction as a measurable and modifiable mechanism in schizophrenia and the Hurst exponent as a candidate biomarker of circuit engagement.

## METHODS AND MATERIALS

### Participants and Study Design

We recruited 30 patients with a schizophrenia spectrum disorder (23 schizophrenia and 7 schizoaffective disorder) and 30 healthy participants and matched groups on age, sex, race, and parental education (**Table 1**). All participants with schizoaffective disorder met full diagnostic criteria for schizophrenia; therefore, the patient sample is referred to throughout as individuals with schizophrenia. Participants were recruited between September 2020 and July 2021 and provided written informed consent for participation. Additional participant and eligibility information is provided in the **Supplement**.

**Table 1.** Demographic and clinical characteristics of healthy control participants and individuals with schizophrenia.

|  | **Healthy Control Participants**<br>N = 30 |  | **Individuals with Schizophrenia**<br>N = 30 |  | **Healthy Control Participants vs. Individuals with Schizophrenia** |  |
|  | **Mean** | **SD** | **Mean** | **SD** | **Statistic (t)** | **p** |
|---|---|---|---|---|---|---|
| **Age (years)** | 34.1 | 10.2 | 35.2 | 12.2 | -0.37 | 0.71 |
| **Parental Education (years)** | 15 | 2.11 | 15.3 | 2.49 | -0.58 | 0.56 |
| **WTAR** | 111 | 9.53 | 105 | 13.3 | 1.94 | 0.06 |
| **CPZ Equivalents** |  |  | 350.09 | 252.55 |  |  |
| **Duration of Illness (years)** |  |  | 13.78 | 11.92 |  |  |
| **Framewise Displacement (mm)** |  |  |  |  |  |  |
| Placebo Scan | 0.215 | 0.068 | 0.230 | 0.123 | 0.57 | 0.57 |
| LEV Scan | 0.239 | 0.093 | 0.259 | 0.149 | 0.62 | 0.54 |
| **PANSS** |  |  |  |  |  |  |
| Positive |  |  | 16.45 | 9.3 |  |  |
| Negative |  |  | 15.52 | 8.45 |  |  |
| General |  |  | 25.9 | 6.85 |  |  |
|  | **N** | **%** | **N** | **%** | **Statistic (X<sup>2</sup>)** | **p** |
| **Sex (Male)** | 21 | 70 | 21 | 70 | 0 | 1 |
| **Race (White)** | 21 | 70 | 24 | 80 | 0.36 | 0.55 |
| **Tobacco Use** |  |  |  |  |  |  |
| No | 26 | 87 | 14 | 47 | 12.43 | 0.002 |
| Yes, continued | 1 | 3 | 11 | 37 |  |  |
| Yes, quit | 3 | 10 | 5 | 17 |  |  |
| **Cannabis Use (last month)** | 1 | 3 | 7 | 23 | 3.6 | 0.06 |
| **Treated with APD** |  |  | 28 | 93 |  |  |
| **Diagnosis** |  |  |  |  |  |  |
| Schizophrenia |  |  | 23 | 77 |  |  |
| Schizoaffective disorder |  |  | 7 | 23 |  |  |

Framewise displacement was summarized for scans marked awake (healthy control participants, placebo = 29 and LEV = 28; individuals with schizophrenia, placebo = 28 and LEV = 28). SD = standard deviation; CPZ = Chlorpromazine; PANSS = Positive and Negative Syndrome Scale; WTAR = Wechsler Test of Adult Reading; APD = Antipsychotic drugs.

Participants completed a randomized, double-blind, placebo-controlled, within-subject crossover study with two visits separated by a washout period of at least one week (**Figure 1, Figure S1**). During one visit, participants received oral placebo and during the other received 500 mg oral LEV (Keppra, UCB Laboratories), with treatment order counterbalanced using a computer-generated randomization schedule prepared by an independent team member. Placebo and LEV capsules were identical in appearance and dispensed by the Vanderbilt University Medical Center Investigational Drug Service. MRI acquisition and blood sampling were performed approximately two hours after drug administration. All but one participant completed both MRI scans, yielding 119 imaging sessions. The study was approved by the Vanderbilt University Medical Center Institutional Review Board (IRB), monitored by an independent study monitor in collaboration with the IRB, and preregistered at ClinicalTrials.gov (NCT04559529). At the time of study design, the seminal study linking BOLD-derived Hurst exponent to E-I imbalance did not exist (17). Therefore, the analyses reported here were not preregistered. For this secondary analysis, we developed the Hurst exponent processing pipeline and wrote the statistical analysis code without knowledge of which visits corresponded to levetiracetam or placebo.

**Figure 1.**
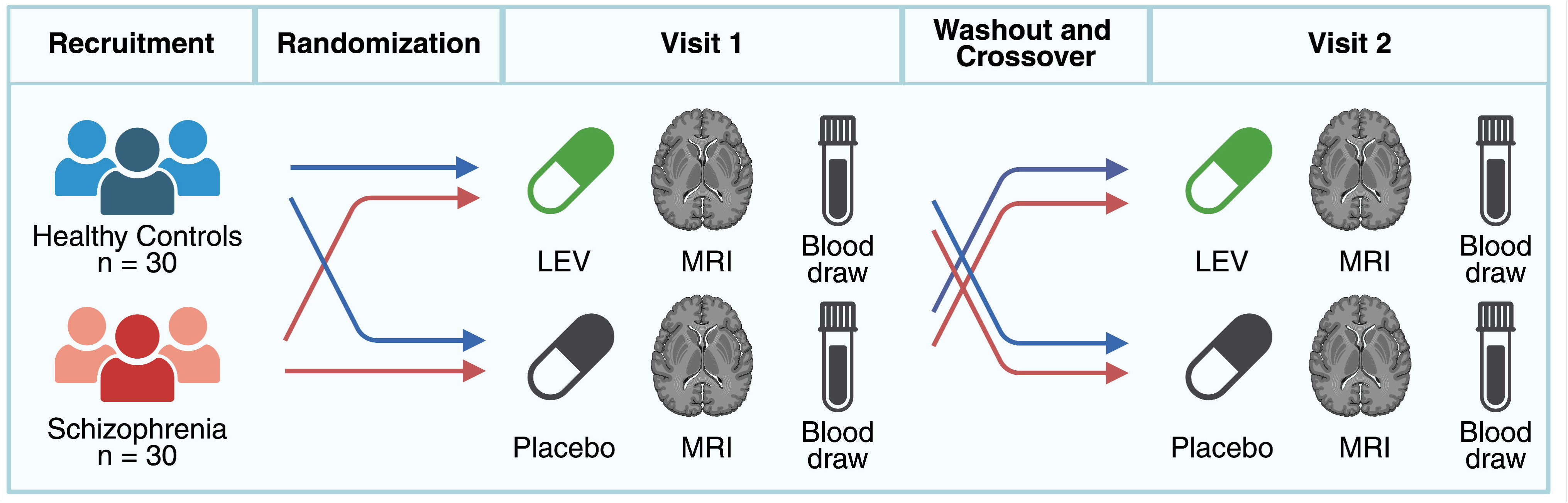
Randomized, double-blind, placebo-controlled crossover study design. Thirty symptomatic individuals with schizophrenia and 30 healthy participants completed a randomized, double-blind, placebo-controlled crossover study. Each participant received 500 mg of oral levetiracetam (LEV) during one visit and placebo during the other, with a washout period of at least 1 week between visits. MRI acquisition and blood collection were performed approximately 2 hours after study drug administration at each visit. All participants but one completed both MRI scans, yielding 119 total imaging sessions.

### Structural Imaging Acquisition and ROI Generation

Structural MRI data were acquired on a 3 T Philips Ingenia scanner at the Vanderbilt University Institute of Imaging Sciences. The 3D T1-weighted scan (voxel resolution: 1 mm^3^; field of view = 256 × 256 mm; number of slices = 170; TE = 3.7 ms; TR = 8.0 ms) was inspected and determined to be free from motion or other artifacts (no images were removed). Participant-specific regions of interest (ROIs) were generated using FreeSurfer version 8.0. Hippocampal ROIs were derived from the hippocampal subfield module and combined to create hippocampal masks for each hemisphere. ACC and DLPFC ROIs are described in the **Supplement**. Segmentations were visually inspected for quality before inclusion.

### Resting-State fMRI Acquisition and Hurst Exponent Processing

Whole-brain resting-state BOLD images were acquired using a single-shot gradient-echo echo-planar imaging sequence with 38 ascending slices, no interslice gap, and a reconstructed voxel size of 3.0 x 3.0 x 3.2 mm (TR = 2.0 s, TE = 28.0 ms, flip angle = 90°, SENSE acceleration factor = 2). Each run comprised 300 volumes. Resting-state functional MRI data were preprocessed using fMRIPrep 24.1.1 followed by post-processing with XCP-D 0.7.5. Processing details are provided in the **Supplement**. Preprocessing included motion correction and spatial normalization to the MNI152NLin2009cAsym template. The nuisance model included cosine regressors with a 128-second cutoff to attenuate slow drift, six motion parameters and their temporal derivatives, and five aCompCor components from each of the white matter and CSF compartments. Following the approach of Trakoshis et al. (17), we modeled each voxel’s residual BOLD time series as a fractionally integrated process and estimated the Hurst exponent using the Haar wavelet transform implemented in the “nonfractal” MATLAB toolbox (29). The estimator used an eight-level wavelet decomposition of all 300 time points. Our modified code is available at https://github.com/baxpr/nonfractal/tree/v1.0.0. Participant-specific anatomical ROIs were generated from FreeSurfer version 8.0. Mean Hurst exponent values were extracted bilaterally from the hippocampus, ACC, and DLPFC ROIs after resampling from the MNI space to the participant-specific ROI space. Additional details are provided in the **Supplementary Methods**.

### Comparison with Previously Generated Neuroimaging Measures

Previously generated hippocampal amplitude of low-frequency fluctuations (ALFF), normalized ALFF, fALFF, and normalized fALFF from the resting-state scan, and hippocampal cerebral blood flow quantified using arterial spin labeling (ASL) measures in the same participant cohort were included to contextualize the magnitude of Hurst exponent diagnostic group effect relative to established neuroimaging metrics. Image processing and derivation of these measures have been described previously (25). No additional image processing was performed for the present study other than the calculation of the Hurst exponent.

### Statistics

Analyses were performed in R (version 4.3.1). Resting-state scans acquired while participants were asleep were excluded. All analyses used linear mixed-effects models with a participant random intercept. Statistical details are provided in the **Supplement**.

For Aim 1, we tested group differences in placebo-condition hippocampal Hurst exponent, adjusting for age, sex, hemisphere, study visit, and framewise displacement. For Aim 2, we tested the group-by-treatment interaction, adjusting for the same covariates. Fixed effects were evaluated using Type II analyses of variance. Significant effects were followed by Holm-adjusted estimated marginal means or trends. Tests were two-sided, with statistical significance defined as *p* < 0.05. Effect sizes were quantified using Cohen’s *f* for regression and Cohen’s *d* for adjusted marginal mean contrasts.

For Aim 3, we tested whether LEV serum concentration and placebo-condition hippocampal Hurst exponent were associated with LEV-related change, defined as hippocampal Hurst exponent after LEV minus hippocampal Hurst exponent after placebo. First, we modeled LEV-induced change as a function of serum concentration, adjusting for placebo-condition Hurst exponent, age, sex, hemisphere, treatment order, and framewise displacement. Second, we tested the group-by-placebo-condition Hurst exponent interaction in two models, using LEV-induced change or LEV-condition Hurst exponent as the outcome and adjusting for age, sex, hemisphere, treatment order, and framewise displacement.

To descriptively compare placebo-condition group effects across imaging measures, the Aim 1 model was repeated for hippocampal ALFF, normalized ALFF, fALFF, normalized fALFF, ASL, and normalized ASL. Cohen’s *f* values for the group effect were compared descriptively; no formal tests comparing effect sizes across measures were performed.

In secondary analyses, we repeated the Aim 1 and Aim 2 models using ACC and DLPFC Hurst exponent as outcomes. Among participants with schizophrenia, we explored the association between chlorpromazine equivalents (CPZE) and placebo-condition hippocampal Hurst exponent, adjusting for age, sex, hemisphere, study visit, and framewise displacement.

## RESULTS

Full model results are reported in the **Supplemental Tables**.

### Hippocampal Hurst Exponent Differs in Schizophrenia under Placebo Conditions

Twenty-nine healthy controls and 27 participants with schizophrenia contributed usable data to these analyses. Participants with schizophrenia exhibited lower hippocampal Hurst exponent than healthy controls (*F*_1,50_ = 11.75, *p* = 0.001; **Figure S2**). Male participants demonstrated higher hippocampal Hurst exponent values than female participants (*F*_1,50_ = 8.32, *p* = 0.006). Effects of hemisphere, age, study visit, or framewise displacement were small to medium and non-significant (**Table S1**).

### LEV Selectively Increases Hippocampal Hurst Exponent in Schizophrenia

Twenty-nine healthy controls and 30 individuals with schizophrenia contributed usable data to these analyses. The diagnostic groups responded differently to treatment, resulting in a group-by-treatment interaction (*F*_1,166_ = 4.41, *p* = 0.037; **Figure 2**). Post hoc analyses of the interaction demonstrated that hippocampal Hurst exponent increased after LEV administration in participants with schizophrenia (t_170.44_ = −2.75, *p_adj_* = 0.027) but not in healthy participants (t_168.14_ = 0.14, *p_adj_* = 0.886). Consistent with these findings, participants with schizophrenia exhibited lower hippocampal Hurst exponent than healthy controls following placebo administration (t_77.40_ = −3.38, *p_adj_* = 0.007), and this group difference was reduced following LEV administration (t_77.08_ = 1.70, *p_adj_* = 0.278). The main effect of group was significant (*F*_1,54_ = 7.58, *p* = 0.008). The main effect of treatment was not significant (*F*_1,172_ = 3.17, *p* = 0.077). Male participants demonstrated higher hippocampal Hurst exponent than female participants (*F*_1,55_ = 5.94, *p* = 0.018). Effects of hemisphere, age, study visit, and framewise displacement were small to medium and non-significant (**Table S2**).

**Figure 2.**
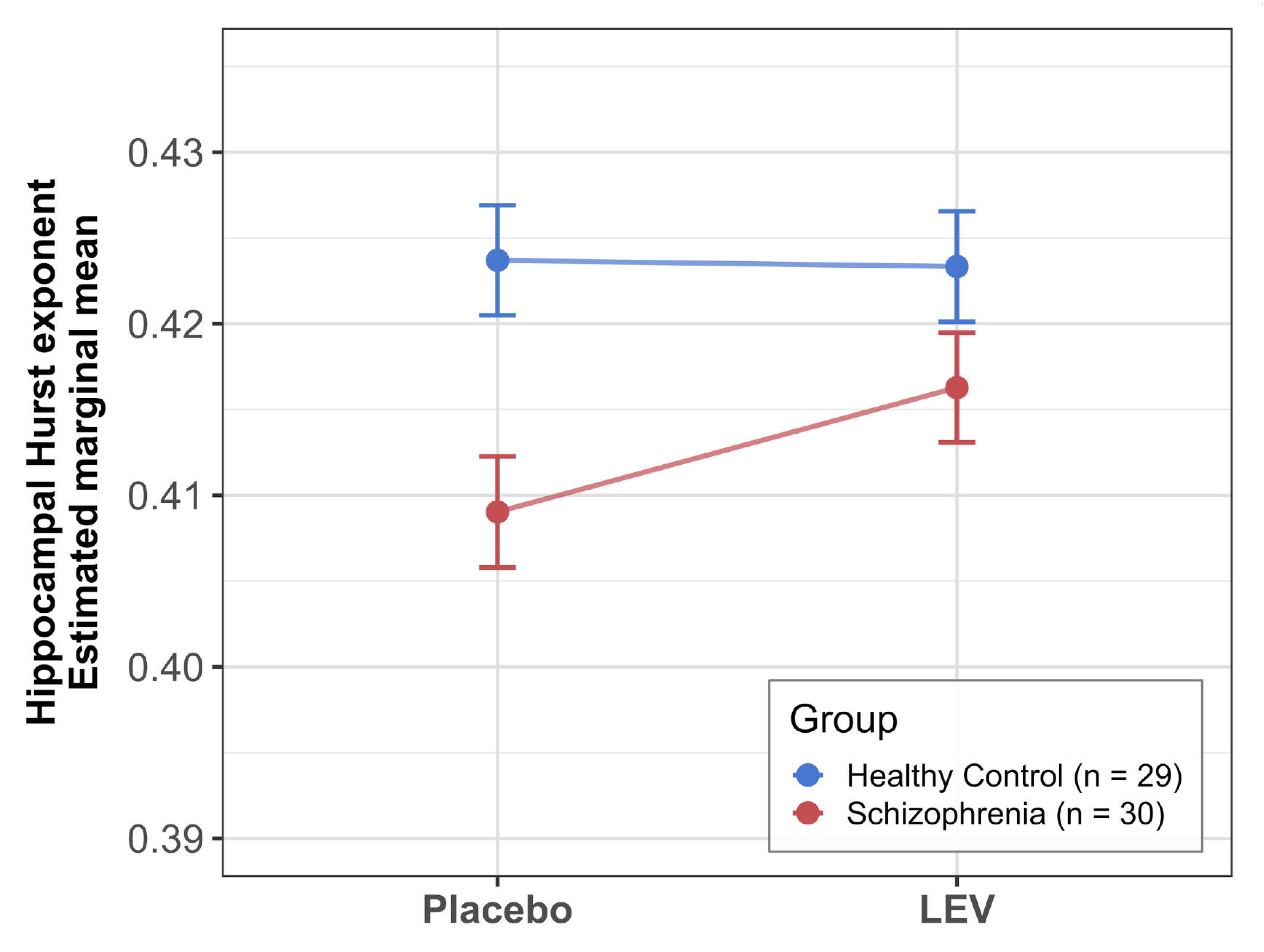
Levetiracetam selectively increases hippocampal Hurst exponent in schizophrenia. Levetiracetam (LEV) increased model-adjusted hippocampal Hurst exponent in participants with schizophrenia but did not change Hurst exponent in healthy control participants (group-by-treatment interaction, *p* = 0.037). Holm-adjusted post hoc comparisons showed a significant increase in participants with schizophrenia under LEV conditions (*p*_adj_ = 0.027), but not in healthy controls (*p*_adj_ = 0.886). Participants with schizophrenia had lower hippocampal Hurst exponent than healthy controls under placebo (*p*_adj_ = 0.007), whereas the group difference was not significant following LEV (*p*_adj_ = 0.278).

### Higher LEV Serum Concentration Predicts Greater Change in Hippocampal Hurst Exponent

Among participants with available serum LEV concentrations (25 healthy controls, 20 participants with schizophrenia, average serum LEV concentration of 8.86 +/− 4.73 ug/mL), higher serum concentration was associated with greater LEV-induced increases in hippocampal Hurst exponent (*F*_1,35_ = 4.49, *p* = 0.041; **Figure 3A**). Placebo-condition Hurst exponent was also associated with LEV-induced treatment difference in Hurst exponent (*F*_1,81_ = 36.86, *p* < 0.001). No significant effects of treatment order, age, hemisphere, sex, or framewise displacement were observed (**Table S3**).

**Figure 3.**
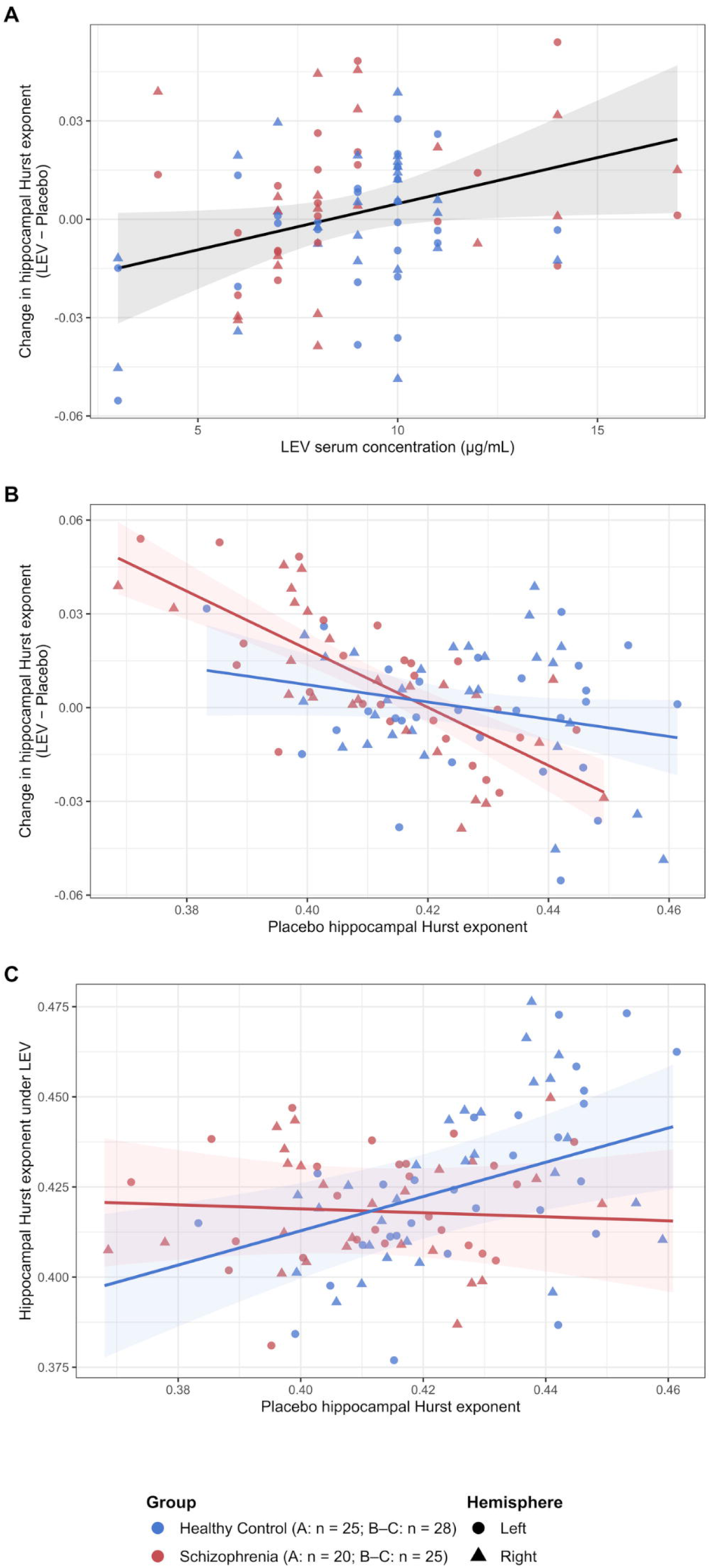
Associations of serum LEV concentration and placebo-condition hippocampal Hurst exponent with LEV-related change. In panel A, higher levetiracetam (LEV) serum concentration was associated with a greater LEV-related increase in hippocampal Hurst exponent (*p* = 0.041). In panel B, lower placebo-condition hippocampal Hurst exponent predicted a greater LEV-related increase (*p* <0.001), and this association was stronger in participants with schizophrenia than in healthy controls (group-by-placebo-condition Hurst exponent interaction, *p* = 0.020). Panel C illustrates a parallel analysis using LEV-condition Hurst exponent as the outcome, showing that placebo-condition Hurst was strongly associated with LEV-condition values in healthy controls (*p* = 0.004) but not in participants with schizophrenia (*p* = 0.775).

### Association Between Placebo-Condition Hurst Exponent and LEV-Related Change

Twenty-eight healthy participants and 25 individuals with schizophrenia provided usable data from both visits and were included in these analyses. In the primary model predicting LEV-induced change in Hurst exponent (LEV − placebo), lower Hurst exponent after placebo predicted greater LEV-induced increases in hippocampal Hurst exponent (*F*_1,97_ = 45.11, *p* < 0.001; **Figure 3B**), and this relationship differed by group (group-by-placebo-condition Hurst exponent: *F*_1,97_ = 5.62, *p* = 0.020). Follow-up slope analyses demonstrated that lower Hurst exponent after placebo predicted greater LEV-induced increases in both healthy controls (t_96_ = −3.26, *p* = 0.002) and participants with schizophrenia (t_97_ = −6.48, *p* < 0.001), although the association was significantly stronger in participants with schizophrenia. No significant effects of hemisphere, age, sex, treatment order, or framewise displacement were observed (**Table S4**). A parallel analysis modeling only LEV-condition Hurst exponent as the dependent variable showed identical conclusions (**Supplemental Results**, **Figure 3C, Table S5**).

Sensitivity analyses adjusted for serum LEV concentration yielded nearly identical results (**Tables S6-S7**). The group-by-placebo-condition Hurst exponent interaction remained significant for both LEV-induced Hurst exponent change (*F*_1,79_ = 4.31, *p* = 0.041) and LEV-condition Hurst exponent (*F*_1,79_ = 4.31, *p* = 0.041). The pattern of simple slopes remained unchanged.

### Comparison of Neuroimaging Metrics

We examined placebo-condition diagnostic group differences across multiple hippocampal neuroimaging metrics using an identical statistical framework. Among imaging measures examined, the Hurst exponent demonstrated the largest observed diagnostic effect size (Cohen’s *f* = 0.49; **Table 2**). Participants with schizophrenia exhibited significantly lower hippocampal Hurst exponent than healthy controls (F_1,50_ = 11.75, *p* = 0.001, Cohen’s *f* = 0.49). Hippocampal fALFF was significantly lower in schizophrenia (F_1,50_ = 9.90, *p* = 0.003, Cohen’s *f* = 0.45), whereas normalized fALFF was significantly higher in schizophrenia (F_1,50_ = 9.12, p = 0.004, Cohen’s *f* = 0.43). Normalized ALFF had a medium effect toward higher values in schizophrenia (F_1,50_ = 3.97, *p* = 0.052, Cohen’s *f* = 0.28), whereas hippocampal CBF had a small effect (F_1,47_ = 0.01, *p* = 0.912, Cohen’s *f* = 0.02) and gray matter-normalized hippocampal CBF had a small to medium effect (F_1,47_ = 1.89, *p* = 0.176, Cohen’s *f* = 0.20).

**Table 2.**
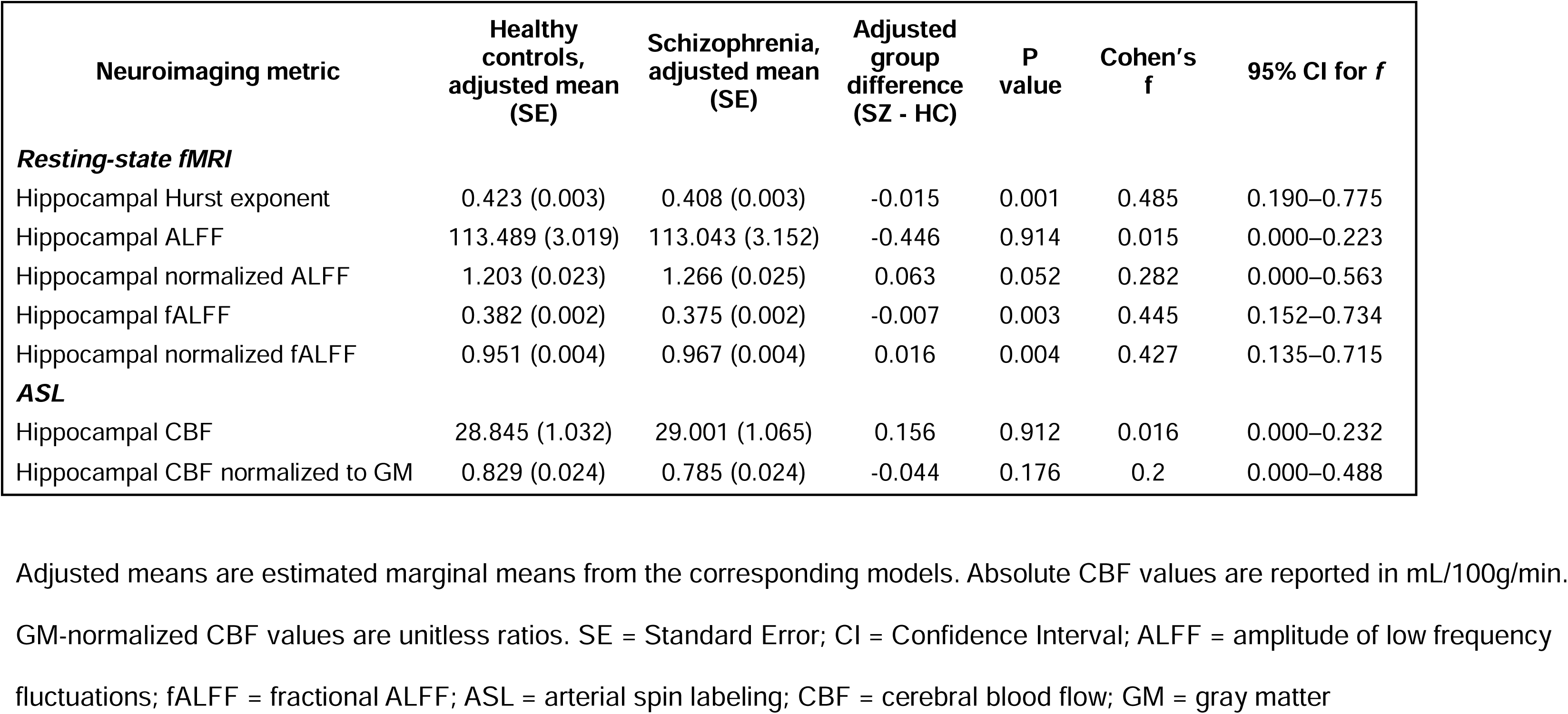
Placebo-condition diagnostic group effects across hippocampal neuroimaging measures.

| **Neuroimaging metric** | **Healthy controls, adjusted mean (SE)** | **Schizophrenia, adjusted mean (SE)** | **Adjusted group difference (SZ - HC)** | **P value** | **Cohen’s f** | **95% CI for *f*** |
|---|---|---|---|---|---|---|
| ***Resting-state fMRI*** |  |  |  |  |  |  |
| Hippocampal Hurst exponent | 0.423 (0.003) | 0.408 (0.003) | -0.015 | 0.001 | 0.485 | 0.190–0.775 |
| Hippocampal ALFF | 113.489 (3.019) | 113.043 (3.152) | -0.446 | 0.914 | 0.015 | 0.000–0.223 |
| Hippocampal normalized ALFF | 1.203 (0.023) | 1.266 (0.025) | 0.063 | 0.052 | 0.282 | 0.000–0.563 |
| Hippocampal fALFF | 0.382 (0.002) | 0.375 (0.002) | -0.007 | 0.003 | 0.445 | 0.152–0.734 |
| Hippocampal normalized fALFF | 0.951 (0.004) | 0.967 (0.004) | 0.016 | 0.004 | 0.427 | 0.135–0.715 |
| ***ASL*** |  |  |  |  |  |  |
| Hippocampal CBF | 28.845 (1.032) | 29.001 (1.065) | 0.156 | 0.912 | 0.016 | 0.000–0.232 |
| Hippocampal CBF normalized to GM | 0.829 (0.024) | 0.785 (0.024) | -0.044 | 0.176 | 0.2 | 0.000–0.488 |

Adjusted means are estimated marginal means from the corresponding models. Absolute CBF values are reported in mL/100g/min. GM-normalized CBF values are unitless ratios. SE = Standard Error; CI = Confidence Interval; ALFF = amplitude of low frequency fluctuations; fALFF = fractional ALFF; ASL = arterial spin labeling; CBF = cerebral blood flow; GM = gray matter

### Effects of Group and LEV in the ACC and DLPFC

No group or group-by-treatment effects were detected in the ACC or DLPFC (see the Supplemental Results, Figure S3, Tables S8-S11).

### Association between Hippocampal Hurst Exponent and Chlorpromazine Equivalents

There was no association between CPZE and hippocampal Hurst exponent in schizophrenia (*F*_1,21_ = 0.33, *p* = 0.743; **Figure S4, Table S12**).

## DISCUSSION

We tested whether hippocampal E-I imbalance represents a measurable and pharmacologically modifiable neural abnormality in schizophrenia using the BOLD-derived Hurst exponent. Under placebo conditions, hippocampal Hurst exponent was reduced in schizophrenia, indicative of a shift toward greater E-I ratio consistent with hippocampal hyperactivity. Following LEV, hippocampal Hurst exponent increased toward healthy participant levels, with the greatest increases among participants who exhibited the greatest placebo-condition abnormalities. Among established neuroimaging measures evaluated in these participants, the Hurst exponent yielded the largest observed group effect size. Altogether, these findings strengthen the rationale for hippocampal E-I imbalance as a mechanistically informed therapeutic target in schizophrenia and support the Hurst exponent as a candidate translational neuroimaging biomarker of circuit dysfunction and target engagement.

Hippocampal hyperactivity is a promising biomarker for schizophrenia associated with symptom severity, transition to psychosis, and illness progression (14–16). However, measuring the E-I dynamics hypothesized to underlie hippocampal hyperactivity has remained challenging (12, 15), as existing in vivo E-I measurements are invasive, carry significant risks, or have significant spatial limitations (30). We report that patients with schizophrenia exhibited lower hippocampal Hurst exponent, indicating altered temporal organization of spontaneous BOLD activity consistent with reduced inhibitory regulation and a relative shift toward excitation. Within the schizophrenia group, placebo-condition Hurst exponent was not associated with chlorpromazine equivalents, consistent with previous studies reporting no association between antipsychotic medication and Hurst exponent values (22, 24). The lack of medication effects differs from measures of hippocampal perfusion, such as ASL, which are impacted by antipsychotic medications (25). Hippocampal Hurst exponent also yielded the largest observed group effect size among conventional functional neuroimaging methods using identical analytic approaches in the same participants. The comparable performance to fALFF measures may reflect fALFF’s normalization to total spectral power (31), which partially captures frequency-domain features related to temporal dynamics also indexed by the Hurst exponent (32). Both measures showed diagnostic group differences under placebo. The LEV–placebo difference in hippocampal Hurst exponent was greater in participants with schizophrenia than in healthy participants, whereas our previous analysis of normalized hippocampal fALFF did not detect a group-by-condition interaction (25). The larger observed group effect for the Hurst exponent under placebo conditions and the group-by-condition interaction may reflect both its long-range temporal organization and its closer biological relationship to the driver of hippocampal circuit pathology, PV+ interneuron dysfunction (21). These properties may position the Hurst exponent as a more proximal index of E-I dysfunction than measures of instantaneous signal amplitude, volume, or perfusion (33, 34) that have captured hippocampal hyperactivity in previous studies of individuals with psychosis (13, 25, 35). Altogether, the biological validity, comparatively large observed effect size, absence of an observed association with antipsychotic medication, and ease of acquisition using noninvasive, routinely collected resting-state fMRI data support the Hurst exponent as a potentially sensitive and mechanistically informative method to detect hippocampal abnormalities in schizophrenia.

Extensive preclinical work suggests that hippocampal E-I imbalance is a pharmacologically modifiable mechanism underlying hippocampal hyperactivity (5, 7, 8). LEV reduces hippocampal pyramidal neuron hyperactivity, normalizes ventral tegmental area dopamine neuron population activity, and improves cognition and social behavior in rodent models of schizophrenia (26, 27). Recent human studies have started testing whether hippocampal hyperactivity can be pharmacologically attenuated in individuals at clinical high-risk (CHR) for psychosis (35) and schizophrenia (25, 36), although conventional neuroimaging measures have not consistently demonstrated target engagement. This study extends this translational work by evaluating a neuroimaging measure more closely linked to the E-I dynamics hypothesized to underlie hippocampal hyperactivity. Acute administration of low-dose LEV selectively increased hippocampal Hurst exponent in participants with schizophrenia, attenuating the placebo-condition group difference and shifting Hurst exponent toward healthy participant levels. Higher serum LEV concentrations were associated with larger increases in hippocampal Hurst exponent across groups, supporting a concentration-response relationship indicative of pharmacologic engagement. LEV modulates neurotransmitter release through SV2A binding and influences PV+ interneuron function through Kv3.1 channels (26, 27), providing complementary pathways through which inhibitory regulation of hippocampal circuits may be restored. A recent systematic review of animal kindling studies reported repeated excitatory stimulation was associated with increased SV2A expression, primarily in hippocampal GABAergic neurons (37). The authors propose that this response strengthens hippocampal inhibition and partially restores E–I balance, whereas a blunted response leaves the circuit biased toward excitation in psychiatric disorders. Our findings support this hypothesis by showing that acute administration of an SV2A ligand attenuates hippocampal excitation in schizophrenia. The convergence of these mechanisms with the direction of the observed hippocampal Hurst exponent changes and their association with serum LEV concentration provides strong evidence for pharmacologic engagement of hippocampal circuit dysfunction consistent with altered E-I balance.

Translating mechanistically informed treatment targets into therapeutic application in schizophrenia will require biomarkers that not only detect group-level differences but also predict treatment response (15, 38). Here, we tested whether placebo-condition hippocampal Hurst exponent was associated with the magnitude of the LEV–placebo difference. In our primary model predicting change in Hurst exponent, lower placebo-condition Hurst was associated with larger LEV-related increase in schizophrenia, suggesting that individuals exhibiting the greatest abnormalities may show the largest physiologic treatment effects. While the negative association of the change score with placebo-condition Hurst exponent is due to within-subject autocorrelation of Hurst exponent between the two treatment conditions, the significant group-by-placebo Hurst exponent interaction showed that the inverse association was stronger in participants with schizophrenia than healthy controls. This group difference suggests a there may be a baseline dependent treatment effect in the schizophrenia group although this interpretation remains preliminary because the placebo-condition Hurst exponent served in place of a true baseline score. Complementary analysis predicting LEV-condition Hurst exponent showed that placebo-condition Hurst exponent remained strongly associated with LEV-condition values only in healthy participants, suggesting that individual differences remained stable across treatment conditions in the absence of underlying circuit dysfunction. These patterns remained significant after adjustment for serum LEV concentrations, indicating that variability in the treatment effect is not because of individual differences in drug exposure. These findings provide preliminary evidence that hippocampal circuit dysfunction may be most amenable to modulation among individuals with the greatest underlying abnormality and highlight the Hurst exponent as a candidate marker for predicting individuals with schizophrenia most likely to respond to hippocampal-targeted interventions.

Contemporary models position hippocampal dysfunction as central to schizophrenia pathology and as a driver of downstream circuit dysfunction (9, 10, 39). Our results are consistent with this framework: significant group and group-by-treatment effects were observed in the hippocampus. Neither effect reached significance in the ACC or DLPFC. Because LEV’s pharmacologic mechanisms are not hippocampus-specific (40), this pattern of effects limited to the hippocampus may reflect the distribution of underlying circuit pathology rather than regional drug action. Future whole-brain analyses are needed to determine the spatial extent of our findings.

This study has limitations. First, it is a secondary re-analysis of an existing trial motivated by recent findings relating the BOLD-derived Hurst exponent to E-I balance (17). Second, the comparison of Hurst exponent with several conventional neuroimaging measures was not a comprehensive evaluation of all functional methods. Further, the comparisons were descriptive and should not be interpreted as demonstrating statistical superiority of the Hurst exponent. Formal tests of differences between measures in adequately powered studies are needed. Third, most participants with schizophrenia (28 of 30) were receiving antipsychotic medication. Studies in antipsychotic-naïve individuals are needed to determine whether lower hippocampal Hurst exponent under placebo and its acute increase following LEV are also observed in the absence of prior antipsychotic exposure. Fourth, the Hurst exponent is an indirect marker derived from the temporal organization of the BOLD signal and does not directly measure synaptic excitation or inhibition (17). Although computational, animal, and human evidence supports its sensitivity to E-I dynamics (17, 20) and PV+ interneuron-mediated mechanisms (21), its neurophysiological determinants are not fully established (33). Finally, the study evaluated the acute effects of a single 500 mg dose of LEV and was designed to assess pharmacologic target engagement rather than clinical efficacy. Whether sustained modulation of hippocampal dysfunction improves cognition, symptoms, or functioning remains unknown.

In summary, these findings provide novel evidence that hippocampal E-I imbalance is pharmacologically modifiable in schizophrenia and support the Hurst exponent as a translational marker of hippocampal circuit dysfunction. Longitudinal studies are needed to determine whether sustained modulation of hippocampal circuit dynamics produces downstream network changes or translates into clinical improvement.

## Data Availability

All data produced in the present study are available upon reasonable request to the authors.

## Acknowledgments

This work was supported by the Charlotte and Donald Test Fund, NIMH grants R01-MH70560 (Heckers) and F30-MH125507 (Roeske), the Vanderbilt Psychiatric Genotype/Phenotype Project, and the Vanderbilt Institute for Clinical and Translational Research (through grant 1-UL-1-TR000445 from the National Center for Research Resources/NIH). This work was conducted in part using the resources of the Center for Computational Imaging at Vanderbilt University Institute of Imaging Science, Nashville, TN.

## REFERENCES

1. Howes OD, Shatalina E: Integrating the neurodevelopmental and dopamine hypotheses of schizophrenia and the role of cortical excitation-inhibition balance. Biol Psychiatry 2022; 92:501–513.

2. Foss-Feig JH, Adkinson BD, Ji JL, et al: Searching for cross-diagnostic convergence: neural mechanisms governing excitation and inhibition balance in schizophrenia and autism spectrum disorders. Biol Psychiatry 2017; 81:848–861.

3. McCutcheon RA, Reis Marques T, Howes OD: Schizophrenia—an overview. JAMA Psychiatry 2020; 77:201–210.

4. Liu Y, Ouyang P, Zheng Y, et al: A selective review of the excitatory-inhibitory imbalance in schizophrenia: underlying biology, genetics, microcircuits, and symptoms. Front Cell Dev Biol 2021; 9:664535.

5. Uliana DL, Lisboa JRF, Gomes FV, et al: The excitatory-inhibitory balance as a target for the development of novel drugs to treat schizophrenia. Biochem Pharmacol 2024; 228:116298.

6. Coyle JT, Paul SM: Novel drug treatments for schizophrenia. Nat Rev Drug Discov 2026; 25:310–330.

7. Kätzel D, Wolff AR, Bygrave AM, et al: Hippocampal hyperactivity as a druggable circuit-level origin of aberrant salience in schizophrenia. Front Pharmacol 2020; 11:486811.

8. Grace AA, Gomes FV: The circuitry of dopamine system regulation and its disruption in schizophrenia: insights into treatment and prevention. Schizophr Bull 2019; 45:148–157.

9. Gee A, Dazzan P, Grace AA, et al: Corticolimbic circuitry as a druggable target in schizophrenia spectrum disorders: a narrative review. Transl Psychiatry 2025; 15:21.

10. Lisman JE, Coyle JT, Green RW, et al: Circuit-based framework for understanding neurotransmitter and risk gene interactions in schizophrenia. Trends Neurosci 2008; 31:234–242.

11. Knight S, McCutcheon R, Dwir D, et al: Hippocampal circuit dysfunction in psychosis. Transl Psychiatry 2022; 12:344.

12. Heckers S, Konradi C: GABAergic mechanisms of hippocampal hyperactivity in schizophrenia. Schizophr Res 2015; 167:4–11.

13. McHugo M, Talati P, Armstrong K, et al: Hyperactivity and reduced activation of anterior hippocampus in early psychosis. Am J Psychiatry 2019; 176:1030–1038.

14. Lieberman JA, Girgis RR, Brucato G, et al: Hippocampal dysfunction in the pathophysiology of schizophrenia: a selective review and hypothesis for early detection and intervention. Mol Psychiatry 2018; 23:1764–1772.

15. Kraguljac NV, McDonald WM, Widge AS, et al: Neuroimaging biomarkers in schizophrenia. Am J Psychiatry 2021; 178:509–521.

16. Tregellas JR: Neuroimaging biomarkers for early drug development in schizophrenia. Biol Psychiatry 2014; 76:111–119.

17. Trakoshis S, Martínez-Cañada P, Rocchi F, et al: Intrinsic excitation-inhibition imbalance affects medial prefrontal cortex differently in autistic men versus women. eLife 2020; 9:e55684.

18. He BJ: Scale-free properties of the functional magnetic resonance imaging signal during rest and task. J Neurosci 2011; 31:13786–13795.

19. Hardstone R, Poil SS, Schiavone G, et al: Detrended fluctuation analysis: a scale-free view on neuronal oscillations. Front Physiol 2012; 3:450.

20. Gao R, Peterson EJ, Voytek B: Inferring synaptic excitation/inhibition balance from field potentials. Neuroimage 2017; 158:70–78.

21. Nishio M, Ellwood-Lowe ME, Woodburn M, et al: The development of neural inhibition across species: insights from the Hurst exponent. J Neurosci 2025; 45:e0025252025.

22. Uscătescu LC, Hyatt CJ, Dunn J, et al: Using the excitation/inhibition ratio to optimize the classification of autism and schizophrenia. Transl Psychiatry 2025; 15:234.

23. Sokunbi MO, Gradin VB, Waiter GD, et al: Nonlinear complexity analysis of brain fMRI signals in schizophrenia. PLoS One 2014; 9:e95146.

24. Varvari I, Doody M, Li Z, et al: Convergent multimodal evidence of cortical excitation-inhibition imbalance in psychosis. bioRxiv, 2026 [preprint]. doi:10.64898/2026.03.31.715583.

25. Roeske MJ, McHugo M, Rogers B, et al: Modulation of hippocampal activity in schizophrenia with levetiracetam: a randomized, double-blind, cross-over, placebo-controlled trial. Neuropsychopharmacology 2024; 49:681–689.

26. Cavichioli AM, Santos-Silva T, Grace AA, et al: Levetiracetam attenuates adolescent stress-induced behavioral and electrophysiological changes associated with schizophrenia in adult rats. Schizophr Bull 2023; 49:68–77.

27. Koh MT, Shao Y, Rosenzweig-Lipson S, et al: Treatment with levetiracetam improves cognition in a ketamine rat model of schizophrenia. Schizophr Res 2018; 193:119–125.

28. McHugo M, Rogers BP, Avery SN, et al: Increased amplitude of hippocampal low frequency fluctuations in early psychosis: a two-year follow-up study. Schizophr Res 2022; 241:260–266.

29. You W, Achard S, Stadler J, et al: Fractal analysis of resting state functional connectivity of the brain, in 2012 International Joint Conference on Neural Networks (IJCNN). Piscataway, NJ, IEEE, 2012, pp 1–8.

30. Ahmad J, Ellis C, Leech R, et al: From mechanisms to markers: novel noninvasive EEG proxy markers of the neural excitation and inhibition system in humans. Transl Psychiatry 2022; 12:467.

31. Zou QH, Zhu CZ, Yang Y, et al: An improved approach to detection of amplitude of low-frequency fluctuation (ALFF) for resting-state fMRI: fractional ALFF. J Neurosci Methods 2008; 172:137–141.

32. Amador-Tejada A, Sharma B, Danielli E, et al: Resting-state functional MRI analyses for brain activity characterization: a narrative review of features and methods. Eur J Neurosci 2025; 62:e70276.

33. Campbell OL, Weber AM: Monofractal analysis of functional magnetic resonance imaging: an introductory review. Hum Brain Mapp 2022; 43:2693–2706.

34. Khalili-Mahani N, Rombouts SARB, van Osch MJP, et al: Biomarkers, designs, and interpretations of resting-state fMRI in translational pharmacological research: a review of state-of-the-art, challenges, and opportunities for studying brain chemistry. Hum Brain Mapp 2017; 38:2276–2325.

35. Livingston NR, Kiemes A, Devenyi GA, et al: Effects of diazepam on hippocampal blood flow in people at clinical high risk for psychosis. Neuropsychopharmacology 2024; 49:1448–1458.

36. Goff DC, Santacatterina M, Capichioni G, et al: Levetiracetam effects on hippocampal blood flow and symptoms in medication-free individuals with nonaffective first episode psychosis (letter). Schizophr Res 2023; 260:140–142.

37. Blasco MB, Pretell Annan CA, Cortes-Navarrete JD, Fonarev A, Rusjan PM, Mizrahi R (2026): Synaptic vesicle glycoprotein 2A and excitatory-inhibitory balance in psychiatric disorders: A systematic review and meta-analysis. JAMA Psychiatry. Published online November 25, 2026.

38. Goff DC, Romero K, Paul J, et al: Biomarkers for drug development in early psychosis: current issues and promising directions. Eur Neuropsychopharmacol 2016; 26:923–937.

39. Chopra S, Segal A, Oldham S, et al: Network-based spreading of gray matter changes across different stages of psychosis. JAMA Psychiatry 2023; 80:1246–1257.

40. Tong X, Patsalos PN: A microdialysis study of the novel antiepileptic drug levetiracetam: extracellular pharmacokinetics and effect on taurine in rat brain. Br J Pharmacol 2001; 133:867–874.

