## Supplemental Text for "Pharmacologic modulation of hippocampal excitation-inhibition imbalance in schizophrenia"

### SUPPLEMENTAL METHODS

#### Participants and Clinical Characteristics

##### Inclusion and Exclusion Criteria

Exclusion criteria included significant medical or neurological illness, age under 18 or over 65, pregnancy, head injury, substance abuse within the preceding month, or any condition precluding study drug administration. Healthy control participants were additionally excluded for any current or lifetime psychiatric illness, psychotropic medication use, or a first degree relative with a psychotic illness.

##### Clinical Characteristics

Psychiatric diagnoses were assessed with the Structured Clinical Interview for DSM-IV, TR (1). We collected clinical data during in-person or virtual interviews during one of the study visits. Clinical symptoms at the time of scanning were characterized using the Positive and Negative Symptom Scale (PANSS) (2). The duration of psychosis was calculated as the amount of time between the date of study enrollment and onset of psychosis, as determined through the Symptom Onset in Schizophrenia Inventory (3), a standardized measure for rating prodromal versus psychotic symptoms. Chlorpromazine equivalents (CPZE) were calculated using published formulas (4,5). Premorbid IQ was estimated using the Wechsler Test of Adult Reading (6). Clinical characteristics are reported in **Table 1** of the main manuscript. Data regarding participant age, sex, race, and ethnicity were obtained through self-reported measures using standardized U.S. Census Bureau classification categories. We did not assess sleep quality or duration.

#### Neuroimaging Methods

##### Anatomical Preprocessing

Data were preprocessed using *fMRIPrep* version 24.1.1 (7,8), which is based on *Nipype* 1.8.6 (9). One T1-weighted (T1w) image was available for each participant at each study session. The T1w image was corrected for intensity nonuniformity (INU) with N4BiasFieldCorrection (10), distributed with ANTs 2.5.3 (11), and used as T1w-reference throughout the workflow. The T1w-reference was then skull-stripped with a *Nipype* implementation of the antsBrainExtraction.sh workflow (from ANTs), using OASIS30ANTs as the target template. Brain tissue segmentation of cerebrospinal fluid (CSF), white matter (WM), and gray-matter (GM) was performed on the brain-extracted T1w using FSL FAST (12). Brain surfaces were reconstructed using Freesurfer version 7.3.2 recon-all (13), and the previously estiamted brain mask was refined using a custom implementation of the Mindboggle method to reconcile ANTs-derived and FreeSurfer-derived cortical gray matter (14). Volume-based spatial normalization to a standard space (MNI152NLin2009cAsym) was performed through nonlinear registration with antsRegistration (ANTs 2.5.3), using brain-extracted versions of the T1w reference and template. The following template was selected for spatial normalization and obtained through *TemplateFlow* (15): *ICBM 152 nonlinear asymmetrical template version 2009c* (16).

##### Functional preprocessing

For the single BOLD run acquired from each participant, the following preprocessing was performed. First, a reference volume was generated *fMRIPrep’s* custom method for head motion correction. Head-motion parameters with respect to the BOLD reference (transformation matrices, and six corresponding rotation and translation parameters) were estimated before any spatiotemporal filtering using FSL MCFLIRT (17). The BOLD reference was then co-registered to the T1w reference using Freesurfer’s bbregister which implements boundary-based registration (18). Co-registration was configured with six degrees of freedom. Several confounding time series were calculated based on the *preprocessed BOLD*: framewise displacement (FD), DVARS, and three region-wise global signals. FD was computed using the formulations described by Power (19) and Jenkinson (17). FD and DVARS were calculated for each functional run, both using their implementations in *Nipype*. The three global signals were extracted within the CSF, the WM, and the whole-brain masks. Additionally, a set of physiological regressors were extracted to allow for component-based noise correction in *CompCor* (20). Principal components were estimated after high-pass filtering the *preprocessed BOLD* time-series (using a discrete cosine filter with 128-s cutoff) for the two *CompCor* variants: temporal (tCompCor) and anatomical (aCompCor). tCompCor components were then calculated from the 2% most variable voxels within the brain mask. For aCompCor, three probabilistic masks (CSF, WM and combined CSF+WM) were generated in anatomical space. The implementation differs from that of Behzadi et al. in that instead of eroding the masks by 2 pixels on BOLD space, a mask of pixels that likely contain a volume fraction of GM is subtracted from the aCompCor masks. This mask is obtained by dilating a GM mask extracted from the FreeSurfer’s *aseg* segmentation, and it ensures components are not extracted from voxels containing a minimal fraction of GM. Finally, these masks were resampled into BOLD space and binarized by thresholding at 0.99 (as in the original implementation). Components were also calculated separately within the WM and CSF masks. For each CompCor decomposition, the *k* components with the largest singular values were retained, such that the retained components’ time series were sufficient to explain 50% of the variance across the nuisance mask (CSF, WM, combined, or temporal). The remaining components were dropped from consideration. The head-motion estimates calculated in the correction step were also placed within the corresponding confounds file. The confound time series derived from head motion estimates and global signals were expanded with the inclusion of temporal derivatives and quadratic terms for each regressor (21). Frames that exceeded a threshold of 0.5 mm FD or 1.5 standardized DVARS were annotated as motion outliers. We retained these frames in the time series used to estimate Hurst exponent. Motion adjustment included the six motion parameters and their temporal derivatives during denoising and scan-level mean FD as a covariate in the hippocampal models. Additional nuisance time series were calculated by principal component analysis of the signal found within a thin band (*crown*) of voxels around the edge of the brain, according to Patriat et al. (22). All resamplings were performed with *a single interpolation step* by composing all the pertinent transformations (i.e. head-motion transform matrices, susceptibility distortion correction when available, and co-registrations to anatomical and output spaces). Gridded (volumetric) resamplings were performed using nitransforms, configured with cubic B-spline interpolation. Many internal *fMRIPrep* operations used *Nilearn* 0.10.4 (23), primarily within the functional processing workflow.

##### Postprocessing of fMRIPrep Outputs

The eXtensible Connectivity Pipeline (*XCP-D*) (21,24) was used to postprocess the outputs of *fMRIPrep* version 24.1.1 (7,8). *XCP-D* was built with *Nipype* version 1.8.6 (9). Native-space T1w images were transformed to MNI152NLin2009cAsym space at 1 mm^3^ resolution. For the single BOLD run acquired from each particiapnt, the following postprocessing was performed. Framewise displacement was calculated from the motion parameters using the formula from Power et al. (19), with a head radius of 50 mm. Nuisance regressors were selected according to the “acompcor” strategy. The top five aCompCor principal components from the white matter and cerebrospinal fluid compartments were selected as nuisance regressors (20), along with the six motion parameters and their temporal derivatives (21,25). As the aCompCor regressors were generated on high-pass filtered data, the associated cosine basis regressors were included. This has the effect of high-pass filtering the data as well. Nuisance regressors were removed from the BOLD data by linear regression using a denoising method based on *Nilearn*’s approach. Processed functional time series were extracted from the residual BOLD signal with *Nilearn’s* *NiftiLabelsMasker* for the Gordon atlas (26).

Many internal operations of *XCP-D* use *AFNI* (27), *ANTs* (11), *TemplateFlow* version 24.2.0 (15), *Matplotlib* version 3.9.0 (28), *NiBabel* version 5.2.1 (29), *Nilearn* version 0.10.4 (23), *NumPy* version 2.0.0 (30), *PyBIDS* version 0.16.4 (31), and *SciPy* version 1.13.0 (32). For more details, see the *XCP-D* website (<https://xcp-d.readthedocs.io>).

##### ACC and DLPFC ROI Generation

Bilateral ACC ROIs were obtained from the Desikan–Killiany cortical parcellation. DLPFC ROIs were generated by combining the rostral and caudal middle frontal gyri from the Desikan–Killiany cortical atlas with Brodmann areas (BA) 9 and 46 projected from the FreeSurfer fsaverage template to each participant’s native cortical surface using surface-based registration. Because BA 9 extends beyond the middle frontal gyrus, the BA 9 mask was anatomically constrained by intersecting it with the Desikan–Killiany middle frontal gyrus mask. Restriction of our DLPFC masks to the middle frontal gyrus of BA 9 and BA 46 is consistent with prior neuroimaging meta-analyses (33), neuroimaging reviews (34), and informed by postmortem abnormalities (35).

#### Statistical Analysis

All analyses used linear mixed-effects models with a random intercept for participant to account for repeated observations across hemispheres and study conditions. Models were implemented in R using the lme4 package (36). Fixed effects were evaluated using Type II analyses of variance implemented with the car package (37). Estimated marginal means and trends were calculated using emmeans (38), with Holm adjustment applied within each family of post hoc comparisons. All tests were two-sided, with statistical significance defined as *p* < 0.05. Cohen’s *f* was used to quantify the effect size of fixed effects, and Cohen’s *d* was calculated for adjusted marginal mean contrasts using the effectsize package (39).

In Aim 1, we tested for group differences in hippocampal Hurst exponent after placebo. We fit a model with group as the primary effect of interest and adjusted for age, sex, hemisphere, study visit, and framewise displacement to account for head motion:

Hurst ~ Group + Age + Sex + Hemisphere + Visit + Framewise displacement + (1 | Participant).

In Aim 2, we examined the effect of LEV on hippocampal Hurst exponent. We fit a model with a group-by-treatment interaction as the primary effect of interest and adjusted for age, sex, hemisphere, study visit, and framewise displacement:

Hurst ~ Group × Treatment + Age + Sex + Hemisphere + Visit + Framewise displacement + (1 | Participant).

In Aim 3, we tested whether LEV serum concentration and placebo-condition hippocampal Hurst exponent were associated with LEV-related change in hippocampal Hurst exponent (Hurst exponent after LEV treatment – Hurst exponent after placebo administration)., We fit a model with LEV serum concentration as the primary effect of interest and adjusted for Hurst exponent after placebo administration, age, sex, hemisphere, treatment order, and framewise displacement:

ΔHurst ~ LEV serum concentration + Hurst_Placebo + Age + Sex + Hemisphere + Treatment order + Framewise displacement + (1 | Participant).

To test whether Hurst exponent after placebo administration predicted LEV-related Hurst exponent change, we fit two models with a group-by-placebo-condition Hurst exponent interaction as the primary effect of interest and adjusted for age, sex, hemisphere, treatment order, and framewise-displacement. In the first model, the dependent variable was LEV-induced change in Hurst exponent (Hurst exponent after LEV treatment – Hurst exponent after placebo administration):

ΔHurst ~ Group × Hurst_Placebo + Age + Sex + Hemisphere + Treatment order + Framewise displacement + (1 | Participant).

In the second model, the dependent variable was LEV-condition Hurst exponent:

Hurst_LEV ~ Group × Hurst_Placebo + Age + Sex + Hemisphere + Treatment order + Framewise displacement + (1 | Participant).

These models were repeated with adjustments for LEV serum concentration:

ΔHurst ~ Group × Hurst_Placebo + Age + Sex + Hemisphere + Treatment order + Framewise displacement + Serum + (1 | Participant).

Hurst_LEV ~ Group × Hurst_Placebo + Age + Sex + Hemisphere + Treatment order + Framewise displacement + Serum + (1 | Participant).

To descriptively compare the magnitude of placebo-condition group effects across imaging measures, mixed-effects models identical to the Aim 1 model were applied to hippocampal ALFF, normalized ALFF, fALFF, normalized fALFF, ASL, and normalized ASL measures from the same participant cohort. The resulting Cohen’s *f* values for the group effect were compared descriptively across measures. No formal tests compared effect sizes across imaging measures.

We repeated the Aim 1 and Aim 2 models to test for group effects and group-by-treatment interactions in ACC and DLPFC Hurst exponent.

We also explored associations between placebo-condition hippocampal Hurst exponent and CPZE among individuals with schizophrenia. We fit a model with CPZE as the primary effect of interest, adjusting for age, sex, hemisphere, study visit, and framewise displacement:

Hurst ~ CPZE + Age + Sex + Hemisphere + Study Visit + Framewise displacement + (1 | Participant).

An *a priori* power analysis was conducted to ensure power to detect differences in hippocampal activity. With 20 participants, the study had 80.3% power to detect such effects on hippocampal BOLD signal (based on Bakker et al. (40), α = 0.05, two-tailed). Of note, the *a priori* power analysis was conducted using a t-test, while the analyses completed in this study used linear mixed-effects models.

### SUPPLEMENTAL RESULTS

#### Association Between Placebo-Condition Hurst Exponent and LEV-Related Change

To address the mathematical coupling inherent in change-score analyses, we next examined whether hippocampal Hurst exponent after placebo administration predicted observed hippocampal Hurst exponent after levetiracetam administration. These models generated similar results. There was a significant interaction between Hurst exponent after placebo and group (*F*_1,97_ = 5.62, *p* = 0.020; **Figure 3C**). In healthy controls, Hurst exponent after placebo positively predicted hippocampal Hurst exponent during levetiracetam administration (*t*_96_ = 2.95, *p* = 0.004), whereas no significant association was observed in participants with schizophrenia (*t*_96_ = -0.34, *p* = 0.775). The difference in slopes between groups remained significant (*t*_97_ = -2.37, *p* = 0.020). No significant effects of hemisphere, age, sex, treatment order, or framewise displacement were observed (**Table S5**).

#### Effects of Group and LEV in the ACC and DLPFC

The group difference in ACC Hurst exponent had a small-to-medium effect and was non-significant (*F*_1,50_ = 3.16, *p* = 0.082; **Figure S3**). Male participants exhibited higher ACC Hurst exponent than female participants with a large effect (*F*_1,50_ = 11.35, *p* = 0.001). Effects of hemisphere, age, study visit, or framewise displacement were small to medium and non-significant (**Table S8**).

The group difference in DLPFC Hurst exponent was small-to-medium (*F*_1,49_ = 3.95, *p* = 0.052; **Figure S3**). Hurst exponent was lower in the right DLPFC than left (*F*_1,49_ = 11.18, *p* = 0.002), and male participants demonstrated higher DLPFC Hurst exponent than female participants (*F*_1,49_ = 4.10, *p* = 0.048). Effects of age, study visit, or framewise displacement were small to medium and non-significant (**Table S9**).

No significant effects of treatment, diagnostic group, or the group-by-treatment interaction were observed for ACC Hurst exponent **(Figure S3)**. Male participants exhibited higher ACC Hurst exponent than female participants (*F*_1,55_ = 5.10, *p* = 0.028). No significant effects of age, study visit, hemisphere, or framewise displacement were observed (**Table S10**).

No significant effects of treatment, diagnostic group, or the group-by-treatment interaction were observed for DLPFC Hurst exponent **(Figure S3)**. DLPFC Hurst exponent decreased with increasing age (*F*_1,56_ = 7.51, *p* = 0.008), and Hurst exponent was higher during the second study visit (*F*_1,164_ = 11.19, *p* = 0.001). No significant effects of sex, hemisphere, or framewise displacement were observed (**Table S11**).

### SUPPLEMENTAL TABLES

#### Supplemental Table 1: Group differences in hippocampal Hurst exponent under placebo

| **Model: Hurst ~ Group + Hemisphere + Age + Sex + Visit + FD + (1 \| Participant)** | | | | | | | | |
| --- | --- | --- | --- | --- | --- | --- | --- | --- |
| **Fixed effects** | **Predictor** | **β** | **SE** | **df** | **t** | **p** | **Cohen’s f** | **f 95% CI** |
|  | (Intercept) | 0.414 | 0.005 | 51.778 | 77.399 | <.001 |  |  |
|  | Group [Schizophrenia] | -0.015 | 0.004 | 50.000 | -3.427 | 0.001 | 0.485 | 0.190–0.775 |
|  | Hemisphere [Right] | -0.002 | 0.001 | 55.000 | -1.367 | 0.177 | 0.184 | 0.000–0.450 |
|  | Age | 0.000 | 0.000 | 50.000 | 1.613 | 0.113 | 0.228 | 0.000–0.508 |
|  | Sex [Male] | 0.015 | 0.005 | 50.000 | 2.885 | 0.006 | 0.408 | 0.117–0.695 |
|  | Visit [LEV Visit 3] | 0.005 | 0.004 | 50.000 | 1.193 | 0.238 | 0.169 | 0.000–0.447 |
|  | FD | 0.018 | 0.023 | 50.000 | 0.789 | 0.434 | 0.112 | 0.000–0.389 |
| **Model summary** | **Statistic** | **Value** |  |  |  |  |  |  |
|  | Participant (Intercept) variance | 0.000 |  |  |  |  |  |  |
|  | Residual variance | 0.000 |  |  |  |  |  |  |
|  | ICC | 0.804 |  |  |  |  |  |  |
|  | Marginal R² | 0.268 |  |  |  |  |  |  |
|  | Conditional R² | 0.857 |  |  |  |  |  |  |

| **Model: Hurst ~ Group * Treatment + Hemisphere + Age + Sex + Visit + FD + (1 \| Participant)** | | | | | | |
| --- | --- | --- | --- | --- | --- | --- |
| **Fixed effects** | **Predictor** | **β** | **SE** | **df** | **t** | **p** |
|  | (Intercept) | 0.404 | 0.005 | 78.373 | 87.312 | <.001 |
|  | Group [Healthy Control] | 0.015 | 0.004 | 78.216 | 3.381 | 0.001 |
|  | Treatment [LEV] | 0.007 | 0.003 | 171.023 | 2.748 | 0.007 |
|  | Hemisphere [Right] | -0.001 | 0.002 | 161.278 | -0.628 | 0.531 |
|  | Age | 0.000 | 0.000 | 55.663 | 0.306 | 0.761 |
|  | Sex [Male] | 0.011 | 0.004 | 55.644 | 2.437 | 0.018 |
|  | Visit [LEV Visit 3] | 0.001 | 0.002 | 167.057 | 0.689 | 0.492 |
|  | FD | 0.021 | 0.015 | 111.195 | 1.392 | 0.167 |
|  | Group [Healthy Control] × Treatment [LEV] | -0.008 | 0.004 | 166.585 | -2.101 | 0.037 |
| **Type II ANOVA** | **Effect** | **df1, df2** | **F** | **p** | **Cohen’s f** | **f 95% CI** |
|  | Group | 1.000, 53.986 | 7.582 | 0.008 | 0.375 | 0.096–0.649 |
|  | Treatment | 1.000, 172.475 | 3.167 | 0.077 | 0.136 | 0.000–0.285 |
|  | Hemisphere | 1.000, 160.609 | 0.394 | 0.531 | 0.050 | 0.000–0.203 |
|  | Age | 1.000, 54.983 | 0.094 | 0.761 | 0.041 | 0.000–0.291 |
|  | Sex | 1.000, 54.965 | 5.938 | 0.018 | 0.329 | 0.047–0.599 |
|  | Visit | 1.000, 166.438 | 0.474 | 0.492 | 0.053 | 0.000–0.205 |
|  | FD | 1.000, 110.307 | 1.897 | 0.171 | 0.131 | 0.000–0.318 |
|  | Group × Treatment | 1.000, 165.962 | 4.407 | 0.037 | 0.163 | 0.000–0.316 |
| **Model summary** | **Statistic** | **Value** |  |  |  |  |
|  | Participant (Intercept) variance | 0.000 |  |  |  |  |
|  | Residual variance | 0.000 |  |  |  |  |
|  | ICC | 0.502 |  |  |  |  |
|  | Marginal R² | 0.155 |  |  |  |  |
|  | Conditional R² | 0.579 |  |  |  |  |

#### Supplemental Table 2: Group-by-treatment interaction in hippocampal Hurst exponent

#### Supplemental Table 3: LEV serum concentration predicting change in Hurst exponent

| **Model: Hurst_change ~ LEV_serum + Hurst_placebo + Group + FD + TreatmentOrder + Hemisphere + Age + Sex + (1 \| Participant)** | | | | | | | | |
| --- | --- | --- | --- | --- | --- | --- | --- | --- |
| **Fixed effects** | **Predictor** | **β** | **SE** | **df** | **t** | **p** | **Cohen’s f** | **f 95% CI** |
|  | (Intercept) | -0.031 | 0.016 | 35.153 | -1.887 | 0.067 |  |  |
|  | LEV serum concentration | 0.003 | 0.001 | 35.044 | 2.119 | 0.041 | 0.346 | 0.000–0.674 |
|  | Placebo Hurst | -0.819 | 0.132 | 80.894 | -6.220 | <.001 | 0.675 | 0.432–0.915 |
|  | Group [Schizophrenia] | -0.006 | 0.006 | 41.474 | -1.026 | 0.311 | 0.154 | 0.000–0.451 |
|  | FD | 0.029 | 0.025 | 35.662 | 1.177 | 0.247 | 0.191 | 0.000–0.510 |
|  | Treatment order [LEV First] | 0.002 | 0.006 | 36.328 | 0.280 | 0.781 | 0.045 | 0.000–0.339 |
|  | Hemisphere [Right] | -0.001 | 0.002 | 42.064 | -0.515 | 0.609 | 0.077 | 0.000–0.367 |
|  | Age | -0.000 | 0.000 | 36.692 | -0.438 | 0.664 | 0.070 | 0.000–0.377 |
|  | Sex [Male] | 0.014 | 0.008 | 36.437 | 1.664 | 0.105 | 0.267 | 0.000–0.585 |
| **Model summary** | **Statistic** | **Value** |  |  |  |  |  |  |
|  | Participant (Intercept) variance | 0.000 |  |  |  |  |  |  |
|  | Residual variance | 0.000 |  |  |  |  |  |  |
|  | ICC | 0.832 |  |  |  |  |  |  |
|  | Marginal R² | 0.375 |  |  |  |  |  |  |
|  | Conditional R² | 0.895 |  |  |  |  |  |  |

#### Supplemental Table 4: Placebo-condition Hurst exponent predicting LEV-induced Hurst exponent change

| **Model: Hurst_change ~ Group * Hurst_placebo + Hemisphere + Age + Sex + Visit + FD + (1 \| Participant)** | | | | | | |
| --- | --- | --- | --- | --- | --- | --- |
| **Fixed effects** | **Predictor** | **β** | **SE** | **df** | **t** | **p** |
|  | (Intercept) | -0.002 | 0.006 | 48.942 | -0.269 | 0.789 |
|  | Group [Healthy Control] | 0.004 | 0.005 | 48.844 | 0.746 | 0.459 |
|  | Placebo Hurst | -1.055 | 0.160 | 96.996 | -6.610 | <.001 |
|  | Hemisphere [Right] | 0.001 | 0.002 | 49.590 | 0.383 | 0.704 |
|  | Age | -0.000 | 0.000 | 45.526 | -0.668 | 0.507 |
|  | Sex [Male] | 0.002 | 0.006 | 47.285 | 0.387 | 0.701 |
|  | Visit [LEV Visit 3] | -0.002 | 0.005 | 45.718 | -0.299 | 0.766 |
|  | FD | 0.011 | 0.021 | 44.496 | 0.504 | 0.617 |
|  | Group [Healthy Control] × Placebo Hurst | 0.531 | 0.219 | 96.510 | 2.420 | 0.017 |
| **Type II ANOVA** | **Effect** | **df1, df2** | **F** | **p** | **Cohen’s f** | **f 95% CI** |
|  | Group | 1.000, 50.827 | 0.482 | 0.491 | 0.097 | 0.000–0.371 |
|  | Placebo Hurst | 1.000, 97.000 | 45.112 | <.001 | 0.682 | 0.460–0.901 |
|  | Hemisphere | 1.000, 51.619 | 0.146 | 0.704 | 0.053 | 0.000–0.317 |
|  | Age | 1.000, 47.555 | 0.446 | 0.507 | 0.097 | 0.000–0.380 |
|  | Sex | 1.000, 49.318 | 0.149 | 0.701 | 0.055 | 0.000–0.325 |
|  | Visit | 1.000, 47.748 | 0.089 | 0.767 | 0.043 | 0.000–0.311 |
|  | FD | 1.000, 46.521 | 0.254 | 0.617 | 0.074 | 0.000–0.357 |
|  | Group × Placebo Hurst | 1.000, 96.549 | 5.618 | 0.020 | 0.241 | 0.030–0.443 |
| **Model summary** | **Statistic** | **Value** |  |  |  |  |
|  | Participant (Intercept) variance | 0.000 |  |  |  |  |
|  | Residual variance | 0.000 |  |  |  |  |
|  | ICC | 0.812 |  |  |  |  |
|  | Marginal R² | 0.385 |  |  |  |  |
|  | Conditional R² | 0.884 |  |  |  |  |

#### Supplemental Table 5: Placebo-condition Hurst exponent predicting LEV-condition Hurst exponent

| **Model: Hurst_LEV ~ Group * Hurst_placebo + Hemisphere + Age + Sex + Visit + FD + (1 \| Participant)** | | | | | | |
| --- | --- | --- | --- | --- | --- | --- |
| **Fixed effects** | **Predictor** | **β** | **SE** | **df** | **t** | **p** |
|  | (Intercept) | 0.418 | 0.006 | 48.942 | 66.740 | <.001 |
|  | Group [Healthy Control] | 0.004 | 0.005 | 48.844 | 0.746 | 0.459 |
|  | Placebo Hurst | -0.055 | 0.160 | 96.996 | -0.346 | 0.730 |
|  | Hemisphere [Right] | 0.001 | 0.002 | 49.590 | 0.383 | 0.704 |
|  | Age | -0.000 | 0.000 | 45.526 | -0.668 | 0.507 |
|  | Sex [Male] | 0.002 | 0.006 | 47.285 | 0.387 | 0.701 |
|  | Visit [LEV Visit 3] | -0.002 | 0.005 | 45.718 | -0.299 | 0.766 |
|  | FD | 0.011 | 0.021 | 44.496 | 0.504 | 0.617 |
|  | Group [Healthy Control] × Placebo Hurst | 0.531 | 0.219 | 96.510 | 2.420 | 0.017 |
| **Type II omnibus tests** | **Effect** | **df1, df2** | **F** | **p** | **Cohen’s f** | **f 95% CI** |
|  | Group | 1.000, 50.827 | 0.482 | 0.491 | 0.097 | 0.000–0.371 |
|  | Placebo Hurst | 1.000, 97.000 | 3.313 | 0.072 | 0.185 | 0.000–0.385 |
|  | Hemisphere | 1.000, 51.619 | 0.146 | 0.704 | 0.053 | 0.000–0.317 |
|  | Age | 1.000, 47.555 | 0.446 | 0.507 | 0.097 | 0.000–0.380 |
|  | Sex | 1.000, 49.318 | 0.149 | 0.701 | 0.055 | 0.000–0.325 |
|  | Visit | 1.000, 47.748 | 0.089 | 0.767 | 0.043 | 0.000–0.311 |
|  | FD | 1.000, 46.521 | 0.254 | 0.617 | 0.074 | 0.000–0.357 |
|  | Group × Placebo Hurst | 1.000, 96.549 | 5.618 | 0.020 | 0.241 | 0.030–0.443 |
| **Model summary** | **Statistic** | **Value** |  |  |  |  |
|  | Participant (Intercept) variance | 0.000 |  |  |  |  |
|  | Residual variance | 0.000 |  |  |  |  |
|  | ICC | 0.812 |  |  |  |  |
|  | Marginal R² | 0.133 |  |  |  |  |
|  | Conditional R² | 0.837 |  |  |  |  |

#### Supplemental Table 6: Placebo-condition Hurst exponent predicting LEV-induced Hurst exponent change, adjusting for LEV serum concentration

| **Model: Hurst_change ~ Group * Hurst_placebo + LEV_serum + Hemisphere + Age + Sex + Visit + FD + (1 \| Participant)** | | | | | | |
| --- | --- | --- | --- | --- | --- | --- |
| **Fixed effects** | **Predictor** | **β** | **SE** | **df** | **t** | **p** |
|  | (Intercept) | -0.010 | 0.008 | 37.628 | -1.282 | 0.208 |
|  | Group [Healthy Control] | 0.006 | 0.006 | 41.080 | 1.033 | 0.308 |
|  | Placebo Hurst | -1.062 | 0.176 | 79.874 | -6.016 | <.001 |
|  | LEV serum concentration | 0.002 | 0.001 | 35.856 | 1.829 | 0.076 |
|  | Hemisphere [Right] | -0.001 | 0.002 | 41.860 | -0.425 | 0.673 |
|  | Age | -0.000 | 0.000 | 36.543 | -0.361 | 0.720 |
|  | Sex [Male] | 0.012 | 0.008 | 36.391 | 1.494 | 0.144 |
|  | Visit [LEV Visit 3] | -0.003 | 0.006 | 36.942 | -0.578 | 0.567 |
|  | FD | 0.028 | 0.023 | 35.339 | 1.184 | 0.244 |
|  | Group [Healthy Control] × Placebo Hurst | 0.523 | 0.246 | 79.699 | 2.128 | 0.036 |
| **Type II ANOVA** | **Effect** | **df1, df2** | **F** | **p** | **Cohen’s f** | **f 95% CI** |
|  | Group | 1.000, 43.009 | 1.049 | 0.312 | 0.156 | 0.000–0.456 |
|  | Placebo Hurst | 1.000, 79.989 | 37.092 | <.001 | 0.681 | 0.436–0.922 |
|  | LEV serum concentration | 1.000, 37.784 | 3.341 | 0.075 | 0.297 | 0.000–0.621 |
|  | Hemisphere | 1.000, 43.791 | 0.181 | 0.673 | 0.064 | 0.000–0.353 |
|  | Age | 1.000, 38.476 | 0.130 | 0.720 | 0.058 | 0.000–0.362 |
|  | Sex | 1.000, 38.323 | 2.225 | 0.144 | 0.241 | 0.000–0.561 |
|  | Visit | 1.000, 38.878 | 0.333 | 0.567 | 0.093 | 0.000–0.404 |
|  | FD | 1.000, 37.263 | 1.401 | 0.244 | 0.194 | 0.000–0.517 |
|  | Group × Placebo Hurst | 1.000, 79.726 | 4.309 | 0.041 | 0.232 | 0.000–0.454 |
| **Model summary** | **Statistic** | **Value** |  |  |  |  |
|  | Participant (Intercept) variance | 0.000 |  |  |  |  |
|  | Residual variance | 0.000 |  |  |  |  |
|  | ICC | 0.818 |  |  |  |  |
|  | Marginal R² | 0.401 |  |  |  |  |
|  | Conditional R² | 0.891 |  |  |  |  |

#### Supplemental Table 7: Placebo-condition Hurst exponent predicting LEV-condition Hurst exponent, adjusting for LEV serum concentration

| **Model: Hurst_LEV ~ Group * Hurst_placebo + LEV_serum + Hemisphere + Age + Sex + Visit + FD + (1 \| Participant)** | | | | | | |
| --- | --- | --- | --- | --- | --- | --- |
| **Fixed effects** | **Predictor** | **β** | **SE** | **df** | **t** | **p** |
|  | (Intercept) | 0.410 | 0.008 | 37.628 | 54.560 | <.001 |
|  | Group [Healthy Control] | 0.006 | 0.006 | 41.080 | 1.033 | 0.308 |
|  | Placebo Hurst | -0.062 | 0.176 | 79.874 | -0.350 | 0.727 |
|  | LEV serum concentration | 0.002 | 0.001 | 35.856 | 1.829 | 0.076 |
|  | Hemisphere [Right] | -0.001 | 0.002 | 41.860 | -0.425 | 0.673 |
|  | Age | -0.000 | 0.000 | 36.543 | -0.361 | 0.720 |
|  | Sex [Male] | 0.012 | 0.008 | 36.391 | 1.494 | 0.144 |
|  | Visit [LEV Visit 3] | -0.003 | 0.006 | 36.942 | -0.578 | 0.567 |
|  | FD | 0.028 | 0.023 | 35.339 | 1.184 | 0.244 |
|  | Group [Healthy Control] × Placebo Hurst | 0.523 | 0.246 | 79.699 | 2.128 | 0.036 |
| **Type II ANOVA** | **Effect** | **df1, df2** | **F** | **p** | **Cohen’s f** | **f 95% CI** |
|  | Group | 1.000, 43.009 | 1.049 | 0.312 | 0.156 | 0.000–0.456 |
|  | Placebo Hurst | 1.000, 79.989 | 2.161 | 0.145 | 0.164 | 0.000–0.384 |
|  | LEV serum concentration | 1.000, 37.784 | 3.341 | 0.075 | 0.297 | 0.000–0.621 |
|  | Hemisphere | 1.000, 43.791 | 0.181 | 0.673 | 0.064 | 0.000–0.353 |
|  | Age | 1.000, 38.476 | 0.130 | 0.720 | 0.058 | 0.000–0.362 |
|  | Sex | 1.000, 38.323 | 2.225 | 0.144 | 0.241 | 0.000–0.561 |
|  | Visit | 1.000, 38.878 | 0.333 | 0.567 | 0.093 | 0.000–0.404 |
|  | FD | 1.000, 37.263 | 1.401 | 0.244 | 0.194 | 0.000–0.517 |
|  | Group × Placebo Hurst | 1.000, 79.726 | 4.309 | 0.041 | 0.232 | 0.000–0.454 |
| **Model summary** | **Statistic** | **Value** |  |  |  |  |
|  | Participant (Intercept) variance | 0.000 |  |  |  |  |
|  | Residual variance | 0.000 |  |  |  |  |
|  | ICC | 0.818 |  |  |  |  |
|  | Marginal R² | 0.221 |  |  |  |  |
|  | Conditional R² | 0.858 |  |  |  |  |

#### Supplemental Table 8: Group differences in ACC Hurst exponent under placebo

| **Model: ACC_Hurst ~ Group + Hemisphere + Age + Sex + Visit + FD + (1 \| Participant)** | | | | | | | | |
| --- | --- | --- | --- | --- | --- | --- | --- | --- |
| **Fixed effects** | **Predictor** | **β** | **SE** | **df** | **t** | **p** | **Cohen’s f** | **f 95% CI** |
|  | (Intercept) | 0.452 | 0.008 | 51.524 | 54.231 | <.001 |  |  |
|  | Group [Schizophrenia] | -0.012 | 0.007 | 50.000 | -1.776 | 0.082 | 0.251 | 0.000–0.532 |
|  | Hemisphere [Right] | -0.003 | 0.002 | 55.000 | -1.669 | 0.101 | 0.225 | 0.000–0.492 |
|  | Age | -0.000 | 0.000 | 50.000 | -0.710 | 0.481 | 0.100 | 0.000–0.377 |
|  | Sex [Male] | 0.026 | 0.008 | 50.000 | 3.369 | 0.001 | 0.476 | 0.182–0.767 |
|  | Visit [LEV Visit 3] | 0.003 | 0.007 | 50.000 | 0.378 | 0.707 | 0.054 | 0.000–0.321 |
|  | FD | -0.036 | 0.035 | 50.000 | -1.016 | 0.314 | 0.144 | 0.000–0.422 |
| **Model summary** | **Statistic** | **Value** |  |  |  |  |  |  |
|  | Participant (Intercept) variance | 0.001 |  |  |  |  |  |  |
|  | Residual variance | 0.000 |  |  |  |  |  |  |
|  | ICC | 0.830 |  |  |  |  |  |  |
|  | Marginal R² | 0.228 |  |  |  |  |  |  |
|  | Conditional R² | 0.869 |  |  |  |  |  |  |

#### Supplemental Table 9: Group differences in DLPFC Hurst exponent under placebo

| **Model: DLPFC_Hurst ~ Group + Hemisphere + Age + Sex + Visit + FD + (1 \| Participant)** | | | | | | | | |
| --- | --- | --- | --- | --- | --- | --- | --- | --- |
| **Fixed effects** | **Predictor** | **β** | **SE** | **df** | **t** | **p** | **Cohen’s f** | **f 95% CI** |
|  | (Intercept) | 0.532 | 0.013 | 49.851 | 41.637 | <.001 |  |  |
|  | Group [Schizophrenia] | -0.020 | 0.010 | 49.000 | -1.988 | 0.052 | 0.284 | 0.000–0.568 |
|  | Hemisphere [Right] | -0.008 | 0.002 | 54.000 | -3.343 | 0.002 | 0.455 | 0.173–0.733 |
|  | Age | -0.000 | 0.000 | 49.000 | -0.665 | 0.509 | 0.095 | 0.000–0.374 |
|  | Sex [Male] | 0.024 | 0.012 | 49.000 | 2.025 | 0.048 | 0.289 | 0.000–0.574 |
|  | Visit [LEV Visit 3] | 0.012 | 0.010 | 49.000 | 1.200 | 0.236 | 0.171 | 0.000–0.453 |
|  | FD | -0.077 | 0.052 | 49.000 | -1.478 | 0.146 | 0.211 | 0.000–0.493 |
| **Model summary** | **Statistic** | **Value** |  |  |  |  |  |  |
|  | Participant (Intercept) variance | 0.001 |  |  |  |  |  |  |
|  | Residual variance | 0.000 |  |  |  |  |  |  |
|  | ICC | 0.893 |  |  |  |  |  |  |
|  | Marginal R² | 0.189 |  |  |  |  |  |  |
|  | Conditional R² | 0.913 |  |  |  |  |  |  |

#### Supplemental Table 10: Group-by-treatment interaction in ACC Hurst exponent

| **Model: ACC_Hurst ~ Group * Treatment + Hemisphere + Age + Sex + Visit + FD + (1 \| Participant)** | | | | | | |
| --- | --- | --- | --- | --- | --- | --- |
| **Fixed effects** | **Predictor** | **β** | **SE** | **df** | **t** | **p** |
|  | (Intercept) | 0.448 | 0.007 | 66.996 | 67.318 | <.001 |
|  | Group [Healthy Control] | 0.012 | 0.006 | 66.798 | 1.938 | 0.057 |
|  | Treatment [LEV] | -0.000 | 0.003 | 165.825 | -0.021 | 0.983 |
|  | Hemisphere [Right] | -0.003 | 0.002 | 157.783 | -1.560 | 0.121 |
|  | Age | -0.000 | 0.000 | 52.378 | -1.540 | 0.129 |
|  | Sex [Male] | 0.015 | 0.007 | 52.305 | 2.259 | 0.028 |
|  | Visit [LEV Visit 3] | 0.002 | 0.002 | 162.678 | 0.776 | 0.439 |
|  | FD | -0.008 | 0.021 | 133.209 | -0.374 | 0.709 |
|  | Group [Healthy Control] × Treatment [LEV] | -0.006 | 0.004 | 162.118 | -1.381 | 0.169 |
| **Type II ANOVA** | **Effect** | **df1, df2** | **F** | **p** | **Cohen’s f** | **f 95% CI** |
|  | Group | 1.000, 54.222 | 2.402 | 0.127 | 0.210 | 0.000–0.479 |
|  | Treatment | 1.000, 171.672 | 2.059 | 0.153 | 0.110 | 0.000–0.259 |
|  | Hemisphere | 1.000, 160.414 | 2.432 | 0.121 | 0.123 | 0.000–0.278 |
|  | Age | 1.000, 54.939 | 2.372 | 0.129 | 0.208 | 0.000–0.474 |
|  | Sex | 1.000, 54.864 | 5.101 | 0.028 | 0.305 | 0.000–0.574 |
|  | Visit | 1.000, 165.155 | 0.601 | 0.439 | 0.060 | 0.000–0.213 |
|  | FD | 1.000, 136.408 | 0.136 | 0.713 | 0.032 | 0.000–0.194 |
|  | Group × Treatment | 1.000, 164.614 | 1.906 | 0.169 | 0.108 | 0.000–0.261 |
| **Model summary** | **Statistic** | **Value** |  |  |  |  |
|  | Participant (Intercept) variance | 0.000 |  |  |  |  |
|  | Residual variance | 0.000 |  |  |  |  |
|  | ICC | 0.625 |  |  |  |  |
|  | Marginal R² | 0.143 |  |  |  |  |
|  | Conditional R² | 0.679 |  |  |  |  |

#### Supplemental Table 11: Group-by-treatment interaction in DLPFC Hurst exponent

| **Model: DLPFC_Hurst ~ Group * Treatment + Hemisphere + Age + Sex + Visit + FD + (1 \| Participant)** | | | | | | |
| --- | --- | --- | --- | --- | --- | --- |
| **Fixed effects** | **Predictor** | **β** | **SE** | **df** | **t** | **p** |
|  | (Intercept) | 0.518 | 0.010 | 69.451 | 49.430 | <.001 |
|  | Group [Healthy Control] | 0.018 | 0.010 | 69.850 | 1.840 | 0.070 |
|  | Treatment [LEV] | -0.002 | 0.005 | 165.563 | -0.474 | 0.636 |
|  | Hemisphere [Right] | -0.005 | 0.003 | 157.733 | -1.540 | 0.126 |
|  | Age | -0.001 | 0.000 | 54.892 | -2.740 | 0.008 |
|  | Sex [Male] | 0.014 | 0.010 | 54.200 | 1.316 | 0.194 |
|  | Visit [LEV Visit 3] | 0.012 | 0.004 | 163.257 | 3.348 | 0.001 |
|  | FD | -0.037 | 0.033 | 134.016 | -1.131 | 0.260 |
|  | Group [Healthy Control] × Treatment [LEV] | -0.004 | 0.007 | 162.708 | -0.582 | 0.561 |
| **Type II ANOVA** | **Effect** | **df1, df2** | **F** | **p** | **Cohen’s f** | **f 95% CI** |
|  | Group | 1.000, 54.259 | 3.053 | 0.086 | 0.237 | 0.000–0.507 |
|  | Treatment | 1.000, 170.408 | 1.572 | 0.212 | 0.096 | 0.000–0.246 |
|  | Hemisphere | 1.000, 158.430 | 2.372 | 0.126 | 0.122 | 0.000–0.278 |
|  | Age | 1.000, 55.591 | 7.506 | 0.008 | 0.367 | 0.093–0.637 |
|  | Sex | 1.000, 54.893 | 1.731 | 0.194 | 0.178 | 0.000–0.443 |
|  | Visit | 1.000, 163.905 | 11.192 | 0.001 | 0.261 | 0.105–0.417 |
|  | FD | 1.000, 134.863 | 1.250 | 0.266 | 0.096 | 0.000–0.265 |
|  | Group × Treatment | 1.000, 163.361 | 0.339 | 0.561 | 0.046 | 0.000–0.198 |
| **Model summary** | **Statistic** | **Value** |  |  |  |  |
|  | Participant (Intercept) variance | 0.001 |  |  |  |  |
|  | Residual variance | 0.001 |  |  |  |  |
|  | ICC | 0.621 |  |  |  |  |
|  | Marginal R² | 0.184 |  |  |  |  |
|  | Conditional R² | 0.691 |  |  |  |  |

#### Supplemental Table 12: Association between CPZE and hippocampal Hurst exponent

| **Model: Hurst ~ CPZE + Hemisphere + Age + Sex + Visit + FD + (1 \| Participant)** | | | | | | | | |
| --- | --- | --- | --- | --- | --- | --- | --- | --- |
| **Fixed effects** | **Predictor** | **β** | **SE** | **df** | **t** | **p** | **Cohen’s f** | **f 95% CI** |
|  | (Intercept) | 0.400 | 0.008 | 21.807 | 52.517 | <.001 |  |  |
|  | CPZE | -0.000 | 0.000 | 21.000 | -0.332 | 0.743 | 0.072 | 0.000–0.480 |
|  | Hemisphere [Right] | -0.000 | 0.002 | 26.000 | -0.175 | 0.863 | 0.034 | 0.000–0.364 |
|  | Age | 0.000 | 0.000 | 21.000 | 0.412 | 0.685 | 0.090 | 0.000–0.506 |
|  | Sex [Male] | 0.009 | 0.008 | 21.000 | 1.244 | 0.227 | 0.272 | 0.000–0.704 |
|  | Visit [LEV Visit 3] | 0.011 | 0.007 | 21.000 | 1.593 | 0.126 | 0.348 | 0.000–0.784 |
|  | FD | 0.015 | 0.028 | 21.000 | 0.534 | 0.599 | 0.117 | 0.000–0.539 |
| **Model summary** | **Statistic** | **Value** |  |  |  |  |  |  |
|  | Participant (Intercept) variance | 0.000 |  |  |  |  |  |  |
|  | Residual variance | 0.000 |  |  |  |  |  |  |
|  | ICC | 0.810 |  |  |  |  |  |  |
|  | Marginal R² | 0.160 |  |  |  |  |  |  |
|  | Conditional R² | 0.840 |  |  |  |  |  |  |

### SUPPLEMENTAL FIGURES

#### Supplemental Figure 1: Study CONSORT Diagram

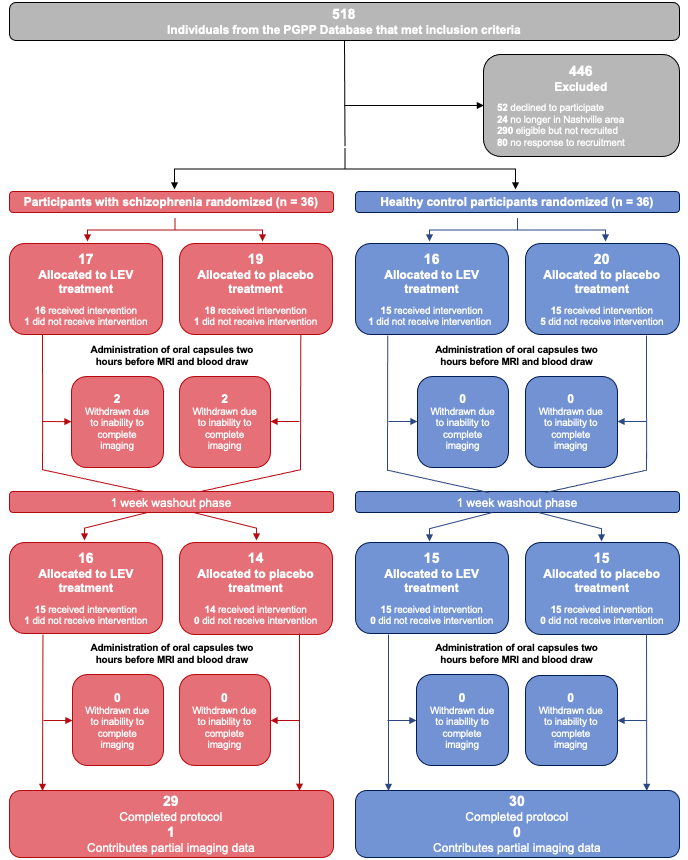

#### Supplemental Figure 2: Observed hippocampal Hurst exponent by group and treatment.

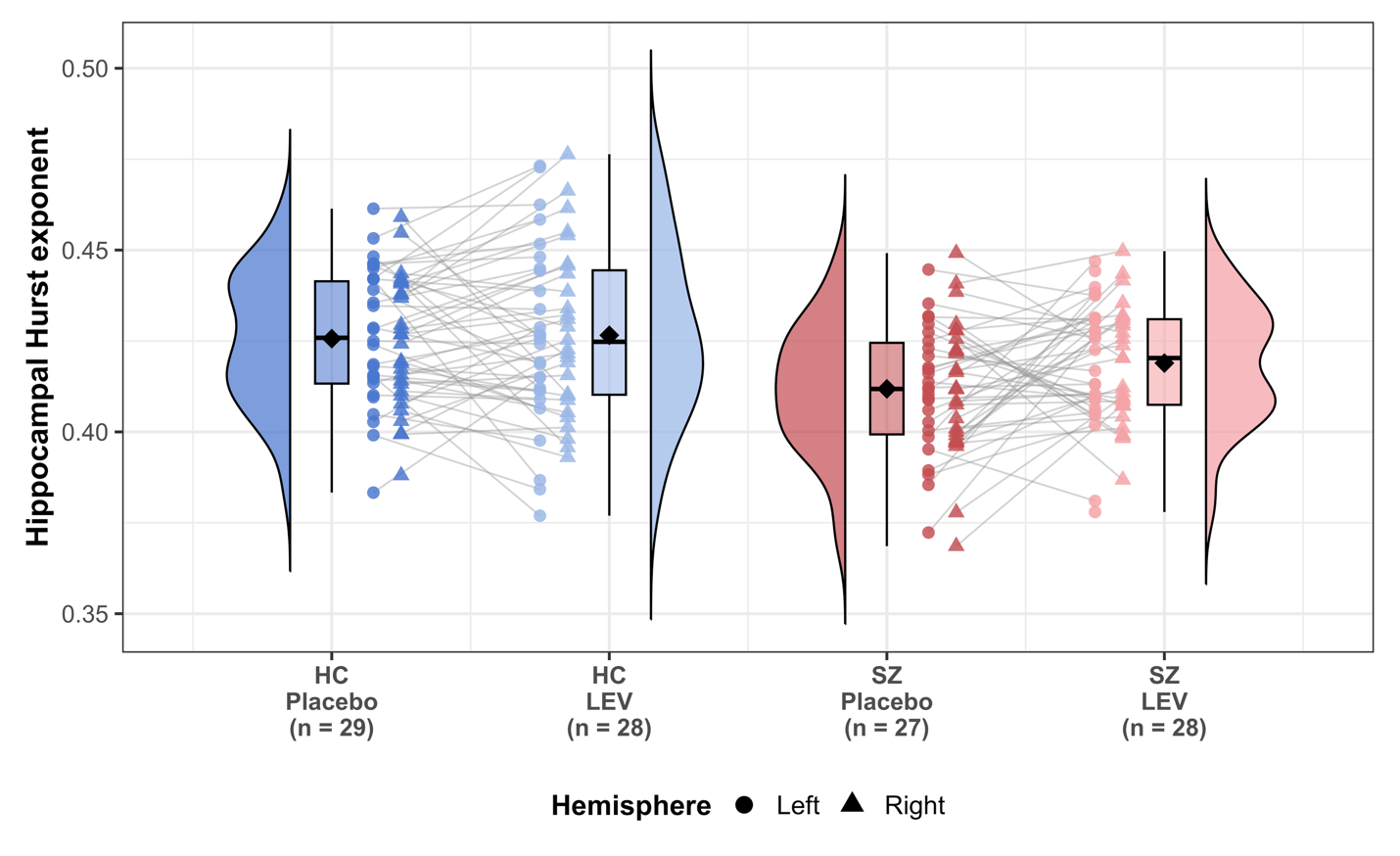

#### Supplemental Figure 3: Observed and model-adjusted cortical Hurst exponent by group and treatment.

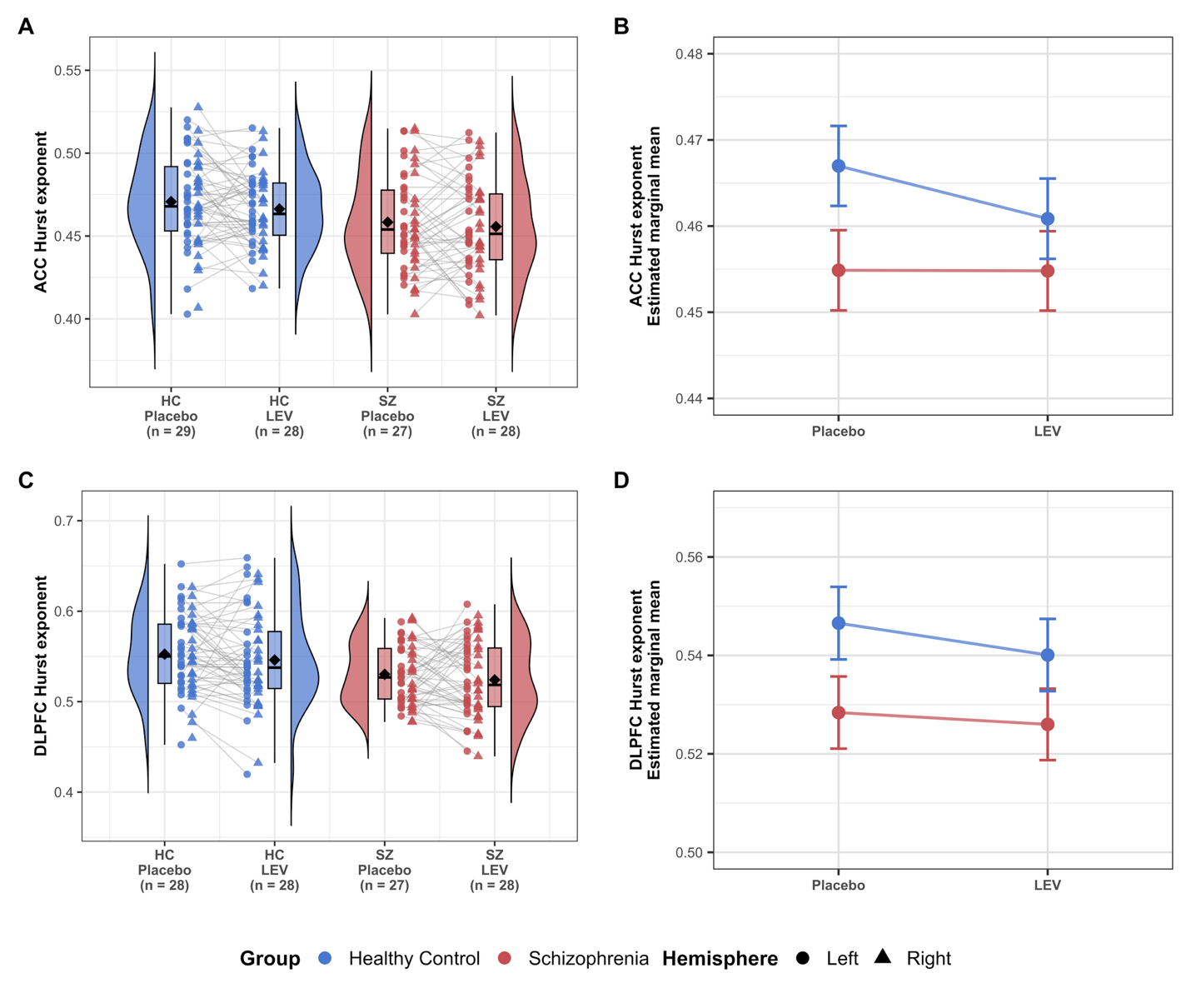

Observed and model-adjusted Hurst exponent values are shown for the anterior cingulate cortex (ACC) and dorsolateral prefrontal cortex (DLPFC). Panels A and B show the observed and model-adjusted ACC results, respectively; panels C and D show the corresponding DLPFC results. No significant group, treatment, or group-by-treatment effects were observed in either region.

#### Supplemental Figure 4: Antipsychotic dose was not associated with placebo-condition hippocampal Hurst exponent

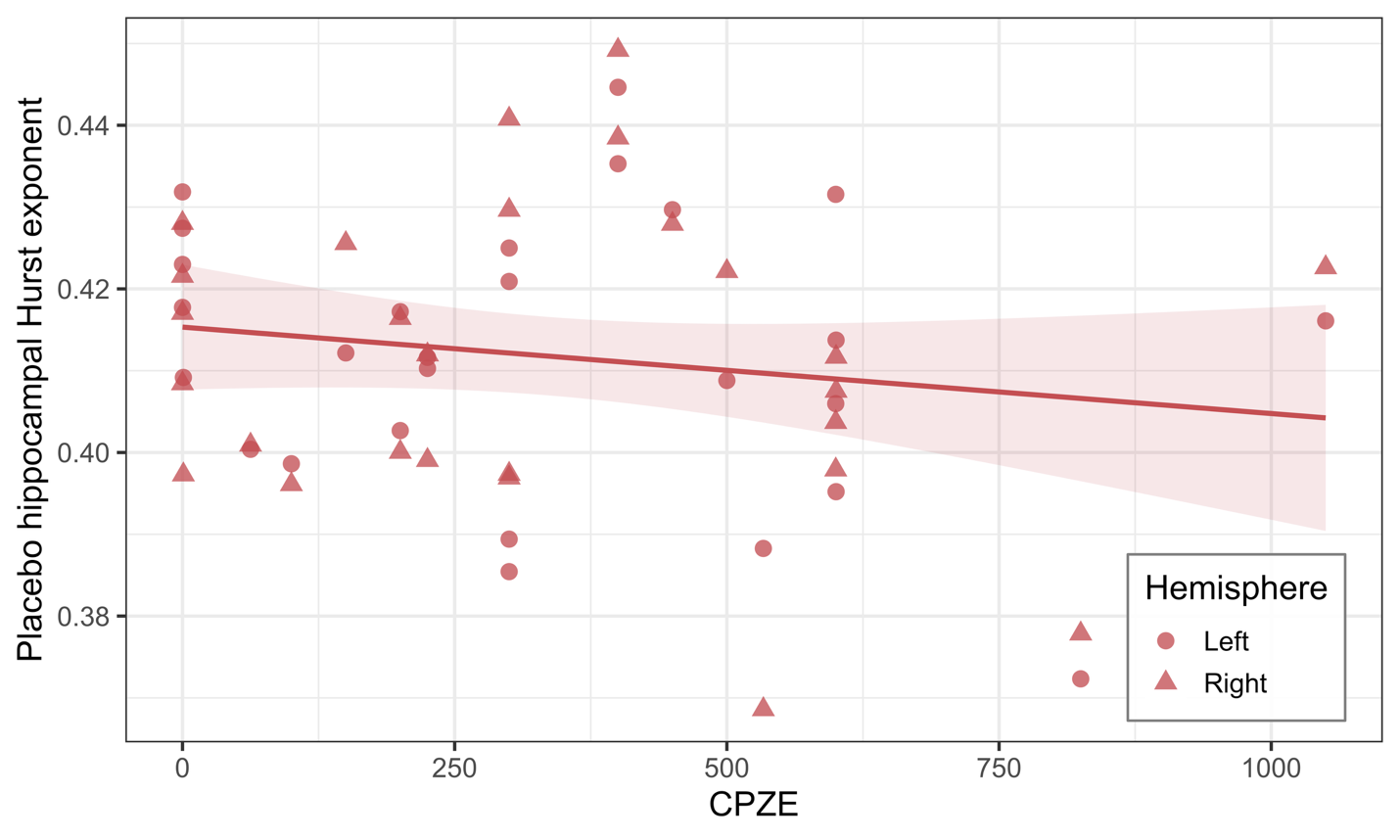

In participants with schizophrenia (n=28), chlorpromazine-equivalent (CPZE) antipsychotic dose was not associated with placebo-condition hippocampal Hurst exponent (*p* = 0.743).

### REFERENCES

1. First MB, Spitzer RL, Gibbon M, et al: Structured Clinical Interview for DSM-IV-TR Axis I Disorders, Research Version, Patient Edition With Psychotic Screen (SCID-I/P W/PSY SCREEN). New York, Biometrics Research, New York State Psychiatric Institute, 2002.
2. Kay SR, Fiszbein A, Opler LA: The positive and negative syndrome scale (PANSS) for schizophrenia. Schizophr Bull 1987; 13:261-276.
3. Perkins DO, Leserman J, Jarskog LF, et al: Characterizing and dating the onset of symptoms in psychotic illness: the Symptom Onset in Schizophrenia (SOS) inventory. Schizophr Res 2000; 44:1-10.
4. Gardner DM, Murphy AL, O’Donnell H, et al: International consensus study of antipsychotic dosing. Am J Psychiatry 2010; 167:686-693.
5. Leucht S, Samara M, Heres S, et al: Dose equivalents for second-generation antipsychotics: the minimum effective dose method. Schizophr Bull 2014; 40:314-326.
6. Wechsler D: Wechsler Test of Adult Reading: WTAR. San Antonio, Tex, Psychological Corporation, 2001.
7. Esteban O, Markiewicz CJ, Blair RW, et al: fMRIPrep: a robust preprocessing pipeline for functional MRI. Nat Methods 2019; 16:111-116.
8. Esteban O, Ciric R, Finc K, et al: Analysis of task-based functional MRI data preprocessed with fMRIPrep. Nat Protoc 2020; 15:2186-2202.
9. Gorgolewski K, Burns CD, Madison C, et al: Nipype: a flexible, lightweight and extensible neuroimaging data processing framework in Python. Front Neuroinform 2011; 5:13.
10. Tustison NJ, Avants BB, Cook PA, et al: N4ITK: improved N3 bias correction. IEEE Trans Med Imaging 2010; 29:1310-1320.
11. Avants BB, Epstein CL, Grossman M, et al: Symmetric diffeomorphic image registration with cross-correlation: evaluating automated labeling of elderly and neurodegenerative brain. Med Image Anal 2008; 12:26-41.
12. Zhang Y, Brady M, Smith S: Segmentation of brain MR images through a hidden Markov random field model and the expectation-maximization algorithm. IEEE Trans Med Imaging 2001; 20:45-57.
13. Dale AM, Fischl B, Sereno MI: Cortical surface-based analysis: I. segmentation and surface reconstruction. Neuroimage 1999; 9:179-194.
14. Klein A, Ghosh SS, Bao FS, et al: Mindboggling morphometry of human brains. PLoS Comput Biol 2017; 13:e1005350.
15. Ciric R, Thompson WH, Lorenz R, et al: TemplateFlow: FAIR-sharing of multi-scale, multi-species brain models. Nat Methods 2022; 19:1568-1571.
16. Fonov VS, Evans AC, McKinstry RC, et al: Unbiased nonlinear average age-appropriate brain templates from birth to adulthood. Neuroimage 2009; 47(suppl 1):S102.
17. Jenkinson M, Bannister P, Brady M, et al: Improved optimization for the robust and accurate linear registration and motion correction of brain images. Neuroimage 2002; 17:825-841.
18. Greve DN, Fischl B: Accurate and robust brain image alignment using boundary-based registration. Neuroimage 2009; 48:63-72.
19. Power JD, Mitra A, Laumann TO, et al: Methods to detect, characterize, and remove motion artifact in resting-state fMRI. Neuroimage 2014; 84:320-341.
20. Behzadi Y, Restom K, Liau J, et al: A component based noise correction method (CompCor) for BOLD and perfusion based fMRI. Neuroimage 2007; 37:90-101.
21. Satterthwaite TD, Elliott MA, Gerraty RT, et al: An improved framework for confound regression and filtering for control of motion artifact in the preprocessing of resting-state functional connectivity data. Neuroimage 2013; 64:240-256.
22. Patriat R, Reynolds RC, Birn RM: An improved model of motion-related signal changes in fMRI. Neuroimage 2017; 144:74-82.
23. Abraham A, Pedregosa F, Eickenberg M, et al: Machine learning for neuroimaging with scikit-learn. Front Neuroinform 2014; 8:14.
24. Ciric R, Rosen AFG, Erus G, et al: Mitigating head motion artifact in functional connectivity MRI. Nat Protoc 2018; 13:2801-2826.
25. Ciric R, Wolf DH, Power JD, et al: Benchmarking of participant-level confound regression strategies for the control of motion artifact in studies of functional connectivity. Neuroimage 2017; 154:174-187.
26. Gordon EM, Laumann TO, Adeyemo B, et al: Generation and evaluation of a cortical area parcellation from resting-state correlations. Cereb Cortex 2016; 26:288-303.
27. Cox RW: AFNI: software for analysis and visualization of functional magnetic resonance neuroimages. Comput Biomed Res 1996; 29:162-173.
28. Hunter JD: Matplotlib: a 2D graphics environment. Comput Sci Eng 2007; 9:90-95.
29. Brett M, Markiewicz CJ, Hanke M, et al: nipy/nibabel: version 5.2.1. Zenodo, 2024.
30. Harris CR, Millman KJ, van der Walt SJ, et al: Array programming with NumPy. Nature 2020; 585:357-362.
31. Yarkoni T, Markiewicz CJ, de la Vega A, et al: PyBIDS: Python tools for BIDS datasets. J Open Source Softw 2019; 4:1294.
32. Virtanen P, Gommers R, Oliphant TE, et al: SciPy 1.0: fundamental algorithms for scientific computing in Python. Nat Methods 2020; 17:261-272.
33. Fusar-Poli P, Perez J, Broome M, et al: Neurofunctional correlates of vulnerability to psychosis: a systematic review and meta-analysis. Neurosci Biobehav Rev 2007; 31:465-484.
34. Rajah MN, D’Esposito M: Region-specific changes in prefrontal function with age: a review of PET and fMRI studies on working and episodic memory. Brain 2005; 128:1964-1983.
35. Selemon LD, Mrzljak J, Kleinman JE, et al: Regional specificity in the neuropathologic substrates of schizophrenia: a morphometric analysis of Broca’s area 44 and area 9. Arch Gen Psychiatry 2003; 60:69-77.
36. Bates D, Mächler M, Bolker B, et al: Fitting linear mixed-effects models using lme4. J Stat Softw 2015; 67:1-48.
37. Fox J, Weisberg S: An R Companion to Applied Regression, ed 2. Thousand Oaks, Calif, Sage Publications, 2011.
38. Lenth RV: emmeans: estimated marginal means, aka least-squares means. R package, 2018. https://cran.r-project.org/package=emmeans.
39. Ben-Shachar MS, Lüdecke D, Makowski D: effectsize: estimation of effect size indices and standardized parameters. J Open Source Softw 2020; 5:2815.
40. Bakker A, Krauss GL, Albert MS, et al: Reduction of hippocampal hyperactivity improves cognition in amnestic mild cognitive impairment. Neuron 2012; 74:467-474.
